# Daytime near-infrared-to-visible light ratio at home and contrast sensitivity

**DOI:** 10.64898/2026.12.28.26371621

**Authors:** Alina N. Ferguson, Wendy Xie, Michael Royer, Dong-Wouk Park

## Abstract

**Purpose:** Light-emitting diode lighting, now in most U.S. homes, emits almost no near-infrared radiation. We related the near-infrared-to-visible ratio of home light to contrast sensitivity, which predicts disability and declines with age before visual acuity.

**Methods:** This exploratory cross-sectional analysis of AI-READI release 3.0.0 included 2,030 adults aged 40 and older with and without type 2 diabetes. A home multispectral sensor yielded the daytime ratio of 910 nm near-infrared to summed visible signals over about 10 days after vision testing. Photopic (primary) and mesopic Mars contrast sensitivity were modeled with participant-clustered regression adjusted for age, site, season, education, eye disease, and hypertension.

**Results:** Per 3.9-fold higher ratio (interquartile range), photopic contrast sensitivity was 0.012 log units higher (95% confidence interval 0.003–0.021, p=0.009), matching a 3.7-year cross-sectional age difference (0.8–6.6), and mesopic 0.011 higher (p=0.047). Waveband estimates were negative at 445–555 nm and positive at longer wavelengths, largest for near-infrared. Adding diabetes, sex, race, ethnicity, body mass index, blood pressure, or daily steps changed the estimate little. Site estimates differed (Seattle 0.021, San Diego 0.023, Birmingham −0.006, p=0.017), but not significantly with seven eyes reading no letters kept, and their random-effects summary included zero.

**Conclusion:** A higher daytime near-infrared-to-visible ratio at home was associated with slightly better contrast sensitivity, although estimates varied by site. These exploratory findings do not show that near-infrared light improves vision but warrant replication with calibrated sensors, including in people with poorer vision.

## Introduction

Contrast sensitivity, which is the ability to detect differences in luminance between objects and backgrounds, affects functional visual disability [1–2]. In older adults, contrast sensitivity can predict falls, mobility, driving performance, and self-reported visual quality of life [1–6]. Impaired contrast sensitivity has been associated with a greater likelihood of incident dementia, physical dependency, and traumatic and all-cause mortality [7–9]. With age, contrast sensitivity declines earlier than high-contrast visual acuity [10]. However, the role of environmental optical radiation on contrast sensitivity is underexplored.

While life evolved under broad-spectrum sunlight ranging from ultraviolet to infrared (300–4000 nm) [11–12], the average U.S. resident spends roughly 87% of their time indoors, and 63% of homes are mostly under the restricted spectrum of modern light-emitting diode (LED) lighting (400–750 nm) [13–15]. Only wavelengths of 400–1400 nm reach the retina [16], and about one-third of the sunlight energy falls within 780–1400 nm [12], whereas white LEDs emit nearly none. According to the International Commission on Illumination, the IR-A band, commonly referred to as near-infrared (NIR), is 780–1400 nm, just beyond the far-red (FR, 700–780 nm) of the visual spectrum [17]. During the day, indoor NIR radiation arrives as daylight through windows, then is attenuated to differing degrees based on orientation, building characteristics, and window glass glazing properties [18–19]. During nighttime, white LEDs emit little energy above 750 nm while 2700 K incandescent lights emit most of their energy as near-infrared and infrared radiation [13, 20]. Illuminance or lux are derived from the photopic luminous efficiency function, which is near zero beyond 700 nm, and color temperature summarizes chromaticity or color tint [21–22], meaning neither quantifies nor incentivizes the inclusion of near-infrared wavelengths. Most homes now use LEDs [15], so their lighting adds little NIR or FR after dark.

FR and NIR radiation have shown biological effects in experimental studies. Their exposure has been associated with positive emotional responses and favorable autonomic physiology effects, including increased heart rate variability, but also with poorer visual search performance [23]. In one observational study, FR- and NIR-enriched classroom lighting was associated with slower axial elongation [24]. Long wavelengths have been studied for visual effects on several measures of contrast sensitivity. In adults over age 40, brief long-wavelength light exposure significantly improved color contrast sensitivity, which may be due to improvement of mitochondrial activity, membrane potential, and adenosine triphosphate production seen in animal models [25–26].

When modern restricted-spectrum LED lighting in the workplace was supplemented with broad-spectrum incandescent desk lamps (400–1500+ nm), color contrast thresholds improved, even for several weeks after the supplemental lighting was removed [11]. In the LIGHTSITE III trial, photobiomodulation (PBM) therapy at 590, 660, and 850 nm improved visual acuity in eyes with dry age-related macular degeneration (AMD), while Mars letter contrast sensitivity did not differ between the treated and sham groups [27]. Earlier uncontrolled studies reported improvements in contrast sensitivity after PBM therapy [28–29]. A PBM device received U.S. Food and Drug Administration authorization for dry AMD treatment in 2024 [30]. However, none of these studies have examined specifically what wavelengths and doses participants were exposed to at home.

Artificial Intelligence Ready and Exploratory Atlas for Diabetes Insights (AI-READI) is a publicly accessible health dataset from three U.S. regions, featuring a balanced representation of diabetes severity levels among participants [31–32]. The AI-READI data includes participants’ contrast sensitivities and measurements from home environmental sensors that include a 910 nm channel among other light intensity measurements [31, 33–35]. Previous cohort studies used light sensors that record only visible wavelengths [36–37]. How the loss of long-wavelength light affects human vision is unknown. In this exploratory analysis using the AI-READI dataset, we investigate whether participants living in homes with a higher daytime NIR-to-visible ratio, reflecting possible greater unfiltered daylight or incandescent light and less LED light, have greater contrast sensitivity.

## Methods

### Study population

AI-READI enrolled adults aged 40 and older balanced by diabetes status, sex, and race and ethnicity from three sites across the country: Seattle, WA, San Diego, CA (Pacific sites), and Birmingham, AL [31]. We analyzed dataset version 3.0.0 [38], which was distributed without direct identifiers under AI-READI Data License Agreement (version 2.0). This study included 2,030 participants (4,040 eyes). The Oregon Health & Science University Institutional Review Board determined that this secondary analysis is not human research (STUDY00030755 and STUDY00030815). The report follows the Strengthening the Reporting of Observational Studies in Epidemiology (STROBE) guidelines for cross-sectional studies.

### Home light measurement

During AI-READI study visits, participants underwent visual testing and received an environmental sensor device (LeeLab Anura) to take home and place in an area they used frequently for approximately 10 days, sampling every 5 seconds [35]. Sensors recorded from July 2023 to May 2025. The LeeLab Anura environmental sensor’s channel configuration matches the ams OSRAM AS7341 multispectral sensor: eight visible wavelength channels centered at 415, 445, 480, 515, 555, 590, 630, and 680 nm, a clear channel, and a 910 nm NIR channel [39]. Channels report relative signals (Online Resource 1).

### Exposure definition

The primary exposure is the natural log of the NIR-to-visible ratio (910 nm signal divided by the summed eight visible channels). Non-finite values, non-positive values, and low-signal readings with summed visible signals below 0.0024 (3 times the summed per-channel increment inferred from the data) were excluded. For each day, the median ratio between 08:00-18:00 local time was computed, accounting for each city’s time zone with daylight savings. A day was eligible for inclusion only if at least 50 readings remained. The home-level NIR-to-visible ratio, which we call the NIR descriptor, was the median of these daily medians over at least 7 days. For the evening descriptor, the same rules were applied for 20:00–24:00, a period dominated by electric lighting except in Seattle summers (Online Resource 1). Throughout, exposure is used in its epidemiologic sense, the variable under study; the ratio is a relative spectral measure, not a radiant exposure (dose).

For comparison, a visible-band descriptor was built for each visible band (Online Resource 2). From 415 nm to 590 nm, each is that channel’s signal relative to the summed signal of the other visible channels. The 630 nm and 680 nm channels were each taken relative to the sum of the six shorter channels.

### Visual function

Contrast sensitivity was measured with the Mars Letter Contrast Sensitivity Test under photopic and mesopic conditions and recorded in log10 units (log contrast sensitivity), following AI-READI’s protocol [31, 34]. Each eye was tested separately and undilated, with near correction (reading glasses or trial frames with +2.00 D lenses). Mesopic testing used a neutral-density occluder and a low-luminance filter lens. The protocol specified a 50 cm distance (40 to 59 cm) and chart luminance of 60 to 120 cd/m² [33], but not how sites checked them. Refractive error was unusable; release 3.0.0 autorefraction sphere values appear to lack minus signs. In our study, photopic contrast sensitivity was the primary outcome, and mesopic contrast sensitivity secondary. A score of 0.00 (no letter read; the chart’s lowest score is 0.04) came from tested eyes with blindness or severe visual impairment, per the AI-READI study team. Such scores were recorded in one eye of each of 9 participants for photopic and 13 for mesopic testing, mostly from Birmingham (Table 1); 7 of these 9 photopic eyes belonged to the 2,030 participants analyzed, 6 of them at Birmingham. The primary and mesopic analyses excluded them as below the chart’s range. Sensitivity analyses kept them as 0.00 or dropped the affected participants (Online Resource 3). Visual acuity letter scores, measured on an electronic chart with participants’ own spectacles or trial frames, were used to identify a near-normal vision subgroup and as a comparison outcome.

**Table 1.** Characteristics of the analytic sample overall and by site.

| **Characteristic** | **All** | **Seattle** | **San Diego** | **Birmingham** |
|---|---|---|---|---|
| Participants | 2,030 | 742 | 611 | 677 |
| Eyes | 4,040 | 1,476 | 1,216 | 1,348 |
| Age, years, mean (SD) | 60.8 (11.2) | 59.1 (11.2) | 63.1 (10.9) | 60.5 (11.1) |
| Sex |  |  |  |  |
| Female | 1,178 (58%) | 405 (55%) | 330 (54%) | 443 (65%) |
| Male | 852 (42%) | 337 (45%) | 281 (46%) | 234 (35%) |
| Race and ethnicity |  |  |  |  |
| White | 720 (35%) | 183 (25%) | 197 (32%) | 340 (50%) |
| Black | 432 (21%) | — | — | 266 (39%) |
| Asian | 458 (23%) | 283 (38%) | — | — |
| Hispanic | 377 (19%) | 153 (21%) | 189 (31%) | 35 (5%) |
| More than one race or other | 43 (2%) | — | — | <10 |
| No diabetes | 706 (35%) | 315 (42%) | 182 (30%) | 209 (31%) |
| Prediabetes or lifestyle-controlled diabetes | 510 (25%) | 199 (27%) | 179 (29%) | 132 (19%) |
| Diabetes on oral or non-insulin injectable medication | 601 (30%) | 177 (24%) | 197 (32%) | 227 (34%) |
| Insulin-dependent diabetes | 213 (10%) | 51 (7%) | 53 (9%) | 109 (16%) |
| Deployed in winter | 551 (27%) | 204 (27%) | 158 (26%) | 189 (28%) |
| Deployed in spring | 596 (29%) | 222 (30%) | 186 (30%) | 188 (28%) |
| Deployed in summer | 402 (20%) | 136 (18%) | 126 (21%) | 140 (21%) |
| Deployed in autumn | 481 (24%) | 180 (24%) | 141 (23%) | 160 (24%) |
| Self-reported cataract | 615 (30%) | 200 (27%) | 185 (30%) | 230 (34%) |
| Other self-reported eye disease | 319 (16%) | 106 (14%) | 105 (17%) | 108 (16%) |
| Self-reported hypertension | 1,008 (50%) | 305 (41%) | 289 (47%) | 414 (61%) |
| Education, years, median (IQR) | 16 (14–18) | 17 (16–19) | 16 (14–18) | 16 (13–18) |
| Photopic contrast sensitivity, log units, median (IQR) | 1.60 (1.48–1.68) | 1.68 (1.56–1.72) | 1.56 (1.44–1.64) | 1.60 (1.44–1.68) |
| Mesopic contrast sensitivity, log units, median (IQR) | 1.32 (1.16–1.44) | 1.40 (1.20–1.44) | 1.32 (1.20–1.40) | 1.20 (1.12–1.36) |
| Visual acuity, letters, median (IQR) | 85 (79–89) | 85 (80–89) | 82 (76–87) | 87 (81–90) |
| Near-infrared-to-visible ratio, log, median (IQR) | -1.00 (-1.80 to -0.43) | -1.17 (-1.88 to -0.60) | -1.20 (-1.96 to -0.61) | -0.66 (-1.46 to -0.17) |
| Calendar days of sensor data, median | 11 | 12 | 11 | 11 |
| Daytime readings per day, median (of 7,200 possible) | 7,198 | 7,198 | 7,198 | 7,198 |
| Photopic values of 0.00 in the full release, eyes (all one eye per participant) | 9 | 1 | 2 | 6 |
| Mesopic values of 0.00 in the full release, eyes (all one eye per participant) | 13 | 1 | 2 | 10 |

Values are No. (%) unless stated. Interval from vision testing to sensor deployment: median 0 days (IQR 0 to 0; range -10 to 49) among the 2,226 participants in the full release with both dates, since the sensor was issued at the study visit. Counts of 0.00 values are also for the full release. Of the 9 photopic eyes, 7 belonged to the analytic sample. Sex and race and ethnicity are self-reported, from AI-READI’s controlled-access tier, with none missing. <10 means fewer than 10 participants, and — means withheld so that a cell under 10 cannot be worked out from the totals. Visual acuity is each eye’s letter score (85 letters = 20/20), in the 4,016 of the 4,040 eyes with a score. SD, standard deviation; IQR, interquartile range.

### Covariates

Covariates were age (linear), years of education, study site, season of sensor deployment, self-reported cataract, other self-reported eye disease (diabetic retinopathy, glaucoma, age-related macular degeneration, or retinal vein occlusion), and self-reported hypertension. Participants’ medications and income were not available in the public data release and thus not included. Adjustment for diabetes group and hemoglobin A1c (HbA1c) is reported as additional categories (Online Resource 4).

Self-reported sex and race and ethnicity came from AI-READI’s controlled-access tier, linked to the analytic file on secure institutional storage under a controlled-access data use agreement. Participants who reported Hispanic or Latino ethnicity were classed as Hispanic, regardless of race. Others were classed by the race they reported, and those reporting two or more races as more than one race. Groups with fewer than 30 participants were combined with more than one race as “more than one race or other.”

### Statistical analysis

Contrast sensitivity of each eye was regressed on the home NIR-to-visible ratio by ordinary least squares, with participant-clustered standard errors to account for within-participant correlation between eyes. Because sensors were reused across homes, sensitivity models clustered errors by device (191 devices) or added device fixed effects. Estimates are expressed per interquartile range (IQR) of the NIR descriptor, 1.37 natural-log units, which is a 3.9-fold difference in the ratio. Covariates were added to a base model of age, site, and season one at a time, then together in the fully adjusted model (Table 2).

**Table 2.** Association of daytime near-infrared descriptor with contrast sensitivity, per IQR (1.37 natural-log units)

| **Model** | **Estimate, log units (95% CI)** | **p-value** | **Participants** |
|---|---|---|---|
| Photopic: age, site, season | 0.011 (0.002 to 0.021) | 0.021 | 2,030 |
| Photopic: + cataract | 0.011 (0.002 to 0.021) | 0.016 | 2,030 |
| Photopic: + other eye disease | 0.011 (0.002 to 0.020) | 0.017 | 2,030 |
| Photopic: + education | 0.012 (0.003 to 0.022) | 0.011 | 2,030 |
| Photopic: + hypertension | 0.011 (0.001 to 0.020) | 0.024 | 2,030 |
| Photopic: fully adjusted | 0.012 (0.003 to 0.021) | 0.009 | 2,030 |
| Mesopic: fully adjusted | 0.011 (0.000 to 0.021) | 0.047 | 2,027 |
| Age 40–59 | 0.009 (-0.003 to 0.021) | 0.13 | 916 |
| Age 60 and older | 0.014 (0.000 to 0.027) | 0.043 | 1,114 |
| Age product term, per 10 years | -0.001 (-0.009 to 0.007) | 0.81 | 2,030 |
| ≥80 letters both eyes, no eye disease | 0.013 (0.004 to 0.023) | 0.005 | 880 |
| ≥85 letters both eyes, no eye disease | 0.009 (-0.0003 to 0.018) | 0.058 | 559 |
| Seattle | 0.021 (0.010 to 0.033) | <0.001 | 742 |
| San Diego | 0.023 (0.005 to 0.041) | 0.015 | 611 |
| Pacific sites combined | 0.022 (0.011 to 0.032) | <0.001 | 1,353 |
| Birmingham | -0.006 (-0.023 to 0.011) | 0.47 | 677 |
| Birmingham minus Pacific (product term) | -0.027 (-0.047 to -0.008) | 0.005 | 2,030 |
| Three sites, test of equal slopes | — | 0.017 | 2,030 |
| Tobit, seven 0.00 eyes kept, all sites | 0.015 (0.005 to 0.025) | 0.002 | 2,030 |
| Tobit, three sites, test of equal slopes | — | 0.47 | 2,030 |
| Evening (20:00-24:00) descriptor | 0.005 (-0.003 to 0.012) | 0.21 | 1,571 |

Effect modification by age (per decade) and by site (Birmingham vs. Pacific) was examined with interaction terms.

A sensitivity analysis was restricted to participants with at least 80 letters (20/25 vision) in both eyes and no reported cataract or other eye disease, then repeated at 85 letters (20/20 vision).

The analysis was exploratory, and p-values are descriptive. Comparisons with 21 other health measures are reported (Online Resource 5). Robustness of the fully adjusted photopic estimate against different variables and conditions was also tested (Online Resources 1 and 4). The primary model and the site, subgroup, and sensitivity models were refit with sex added, then with sex and race and ethnicity added (White as reference) (Online Resource 6). Five further analyses, scripted before they were run, are all reported in Online Resource 7: sensor room, the descriptor in quarters, one observation per participant, visual acuity as a comparison outcome, and exclusions by site. Eighteen more, also scripted before they were run, are in Online Resource 8, including a left-censored (Tobit) model. Analyses by acuity and reported eye disease, chosen after the main results, are in Online Resource 9. About 20 analyses, varying the time period, outcome, subgroup and covariates, were run during pipeline development before the final specification. Analyses used Python 3.11.17, pandas 2.1.4, and statsmodels 0.15.0.

### Large language model use

Claude (Anthropic) helped write the analysis and plotting code, including the code for the controlled-access analysis, and helped prepare and edit the text. The authors verified all output and take full responsibility for the manuscript. Claude never received participant-level data.

## Results

### Sample and exposure

Of the 2,280 participants in release 3.0.0 [33], 2,231 had a home sensor file (Online Resource 7). The median recording length was 10.5 days per home. Of these homes, 2,069 met the daytime eligibility rule. The final analytic sample comprised 2,030 participants (4,040 eyes) with photopic contrast sensitivity measurements and complete covariate data (Table 1). Twenty participants contributed one eye, because the other scored 0.00 (7 participants) or had no photopic score (13 participants, all in Seattle or San Diego). Of the 2,030 participants, 58% were female, 35% were White, 23% Asian, 21% Black, and 19% Hispanic (Table 1). The NIR descriptor had an IQR of 1.37 natural-log units, compared to 0.13 to 0.37 for the visible-band descriptors.

### Contrast sensitivity

Photopic contrast sensitivity was 0.012 log units higher per IQR of the NIR-to-visible ratio (95% confidence interval [CI] 0.003–0.021; p=0.009) after full adjustment (Table 2; Fig. 1). With age at −0.032 log units per decade, the estimate matched a cross-sectional age difference of 3.7 years (95% CI 0.8 to 6.6) (Online Resource 8). Unadjusted, it was 0.004 (95% CI −0.006 to 0.015). The sites differed in both measures, with higher ratios in Birmingham homes (Table 1), and adjusting for age, site, and season gave 0.011. Mesopic contrast sensitivity showed a similar estimate with a wider interval (0.011, 95% CI 0.000–0.021; p=0.047). Waveband estimates were negative at 445–555 nm and positive at longer wavelengths, largest for NIR. The 515 nm estimate had the smallest p-value of any descriptor (−0.009; p=0.002) (Online Resource 2).

**Fig. 1.**
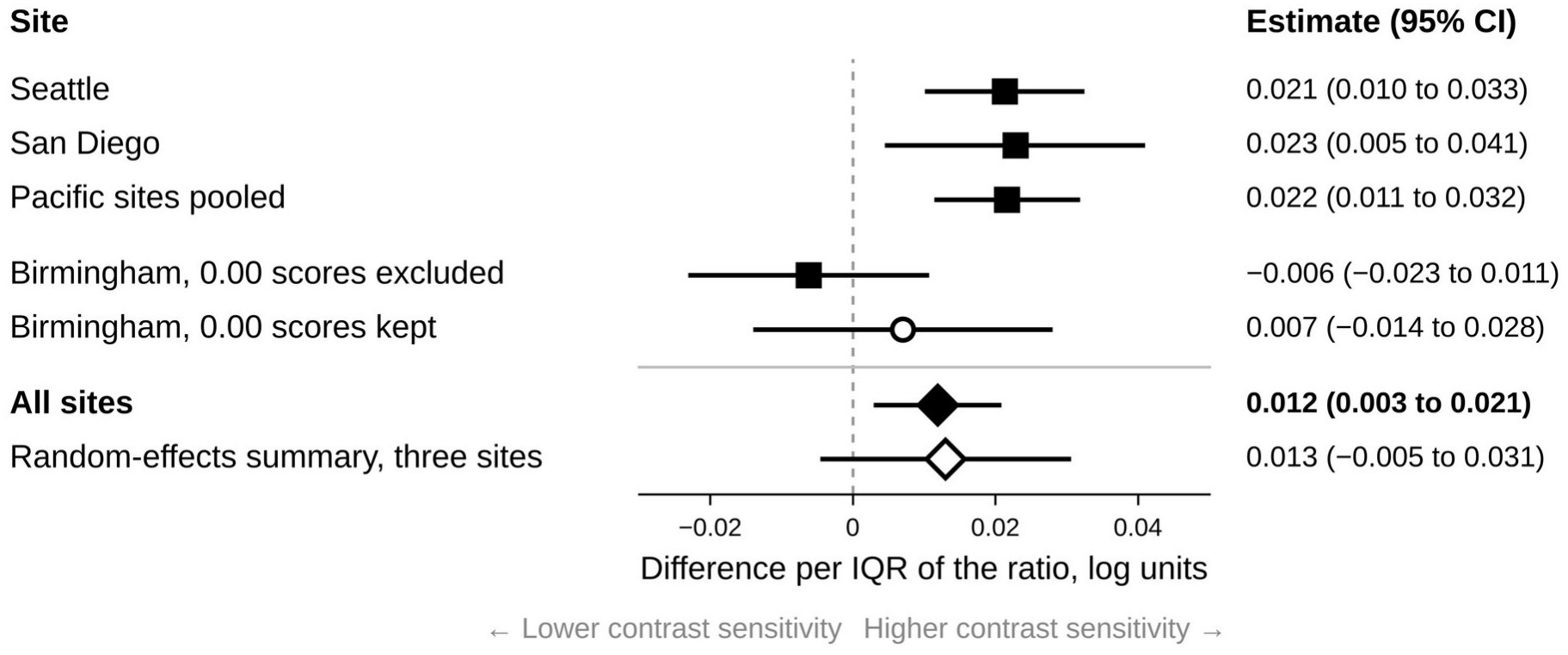
**Site-specific associations between the daytime near-infrared-to-visible ratio and photopic contrast sensitivity** Differences in photopic contrast sensitivity (log units) per interquartile range (IQR) of the daytime near-infrared-to-visible ratio, from fully adjusted models, all on the pooled IQR scale (1.37 natural-log units). Squares are the estimates for each Pacific site, the Pacific sites pooled, and Birmingham with contrast sensitivity scores of 0.00 excluded (primary analysis). The open circle is Birmingham with those scores kept. The filled diamond is the all-site estimate from the single pooled model, not a summary of the rows above it. The open diamond is a DerSimonian–Laird random-effects summary of the three site estimates (Seattle, San Diego, and Birmingham with 0.00 scores excluded), whose Hartung–Knapp interval is wider (−0.027 to 0.053). Horizontal lines are 95% confidence intervals (CIs), and the dashed vertical line marks no difference. Participants: Seattle 742, San Diego 611, Birmingham 677, all sites 2,030

There was no evidence of an age interaction (interaction term p=0.81). The positive association persisted in 880 participants with at least 80 letters in both eyes and no reported eye disease (0.013; 95% CI 0.004–0.023) and was smaller in 559 with at least 85 letters (0.009; 95% CI −0.0003 to 0.018). In the better eye (higher contrast sensitivity) of 775 participants with no reported eye disease and at least 85 letters in that eye, the estimate was 0.003 (95% CI −0.005 to 0.012). Unsigned sphere and cylinder changed neither this nor the full-sample estimate (Online Resource 8). The estimate did not differ detectably by each eye’s acuity (p=0.57), between a participant’s worse- and better-seeing eye (p=0.099), or by any reported eye disease (p=0.89). In a split chosen after these results, it was stronger with reported retinal disease than with none (difference 0.046, p=0.062), significantly so only with the seven 0.00 eyes kept (p=0.022), and not with glaucoma alone (Online Resource 9).

In the 1,975 participants with HbA1c data, the fully adjusted estimate was 0.013 (95% CI, 0.004–0.022) and remained similar after adjustment for diabetes group (0.013) or HbA1c (0.014) (Online Resource 4). The association persisted after accounting for shared sensor use (0.011; 95% CI, 0.001–0.020). Modeled together as home medians, the estimate was 0.016 for NIR (95% CI, 0.003–0.030) and −0.010 for visible (95% CI, −0.023–0.004) (Online Resource 4). Added to the descriptor itself, the visible signal showed no detectable association (p=0.11), consistent with the ratio’s equal-and-opposite weighting (Online Resource 8). Adding body mass index, systolic blood pressure, and daily steps moved the estimate from 0.0092 to 0.0089 in the 1,891 participants with all three (Online Resource 8). Leaving out the tenth of homes whose sensor warmed most by day, a possible sign of direct sun on it or of a home without air conditioning, gave 0.008 (95% CI −0.001 to 0.017) (Online Resource 8).

Adding sex and race and ethnicity left the estimate at 0.0116 (95% CI 0.0026 to 0.0205), and adding them with diabetes group and HbA1c gave 0.0135 (95% CI 0.0045 to 0.0225) in the same 1,975 participants (Online Resource 6).

Adding the sensor’s room left the estimate at 0.012 (Online Resource 7). With one observation per participant, the estimate was 0.011 for the better eye. Visual acuity showed no association with the NIR descriptor (−0.01 letters per IQR; 95% CI −0.47 to 0.46; p=0.98), and adjustment for acuity left the contrast sensitivity estimate at 0.012 (95% CI 0.004 to 0.019). In standard deviation units, the contrast sensitivity slope exceeded the acuity slope by 0.065 (95% CI 0.012 to 0.117; p=0.016) (Online Resource 8).

With the NIR descriptor in quarters, adjusted means in the three upper quarters were 0.012, 0.028, and 0.012 above the lowest (Fig. 2). The trend was 0.005 per quarter (95% CI −0.0002 to 0.011; p=0.060), and a squared term added to the primary model gave no evidence of curvature (p=0.48), nor did a spline (p=0.52). With the evening descriptor in the same model, the daytime estimate was 0.013 (95% CI 0.002 to 0.024) and the evening estimate 0.003 (95% CI −0.005 to 0.010), which did not differ significantly (p=0.18). In homes with low evening ratios, as expected under LED light, the daytime estimate was 0.014 (95% CI 0.002 to 0.025) (Online Resource 8).

**Fig. 2.**
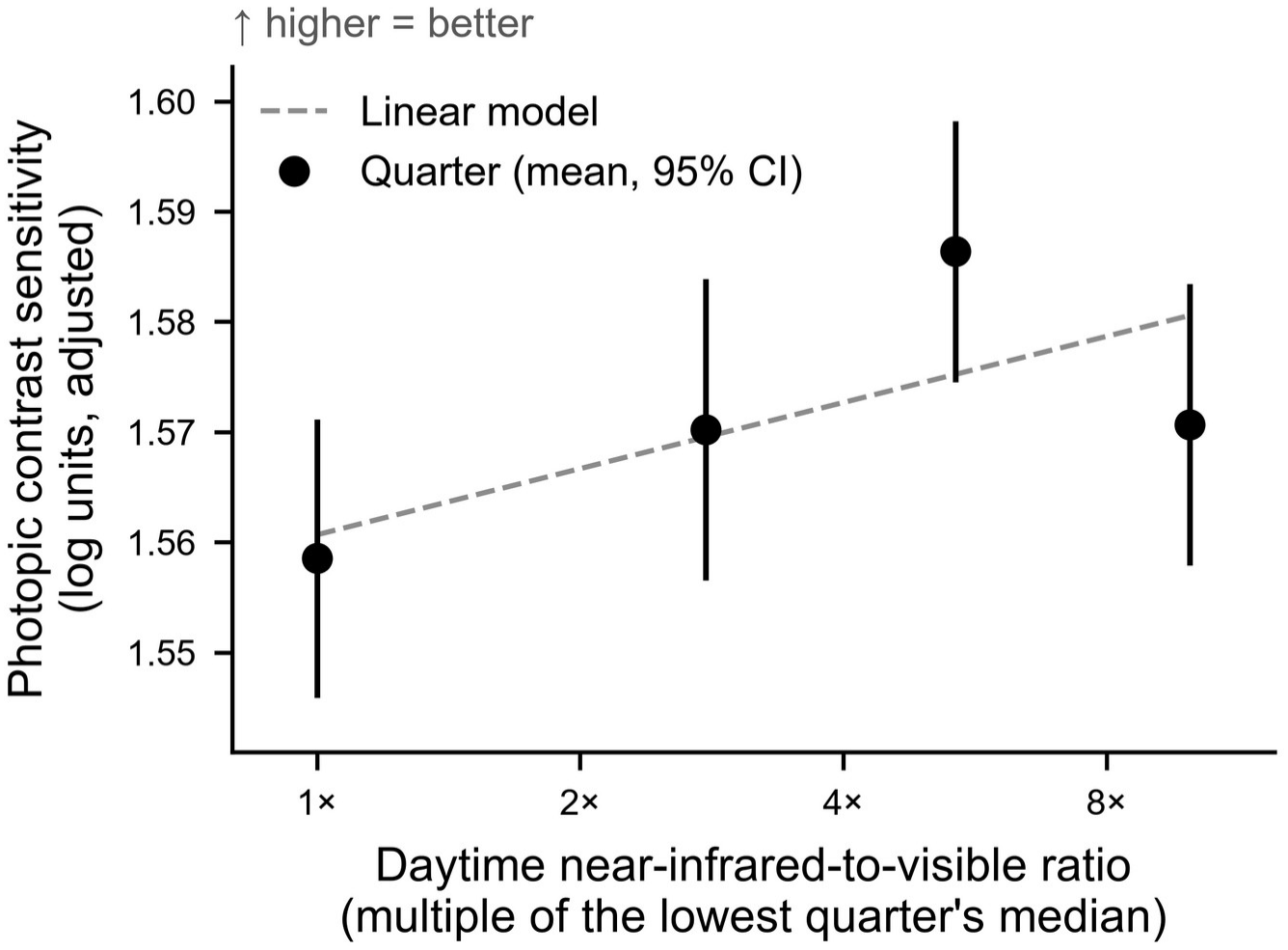
Photopic contrast sensitivity by quarter of the daytime near-infrared-to-visible ratio. Adjusted mean photopic contrast sensitivity (log units) in each quarter of the daytime near-infrared-to-visible ratio, from the fully adjusted model on both eyes with the ratio in quarters and errors clustered on participant (507 or 508 participants per quarter). Points are placed at each quarter’s median ratio, shown as a multiple of the lowest quarter’s median on a logarithmic axis (1.0, 2.8, 5.4, and 10.0). Vertical lines are 95% confidence intervals (CIs). The dashed line is the fully adjusted linear model. The vertical axis spans about 0.06 log units, and one chart letter is 0.04 log units

### Site (exploratory)

The estimate was 0.021 (95% CI, 0.010–0.033) in Seattle, 0.023 (95% CI, 0.005–0.041) in San Diego, and −0.006 (95% CI, −0.023 to 0.011) in Birmingham (Table 2; Fig. 1). The three differed (p=0.017), the Birmingham-minus-Pacific difference was −0.027 (95% CI, −0.047 to −0.008; p=0.005), and a DerSimonian–Laird random-effects summary of the three was 0.013 (95% CI −0.005 to 0.031). With the seven eyes scored 0.00 kept as censored scores, the all-site estimate was 0.015 (95% CI 0.005 to 0.025) and the sites no longer differed significantly (p=0.47), as with the scores kept as values (Table 2; Online Resources 3 and 8).

## Discussion

In this exploratory analysis of 2,030 adults, homes with a higher daytime NIR-to-visible ratio were associated with slightly better contrast sensitivity by 0.012 log units per IQR, matching a 3.7-year cross-sectional age difference. Visual acuity showed no association, and its slope differed from that of contrast sensitivity. Acuity is probably the less sensitive measure, at least for this population: in other studies, it stayed normal while contrast sensitivity fell with age [10] and diabetes [40], or while foveal cone density fell by half [41], and most eyes in this study saw normally (median 85 letters, about 20/20).

### What the descriptor captures

The exposure is a ratio of sensor signals, not a calibrated fraction of light energy. A higher ratio indicates relatively greater NIR than visible signal, which could reflect higher NIR, lower visible signal, or both. Incandescent and halogen lamps, still the main lighting in 10% of U.S. homes in 2024 [15], give a higher ratio than daylight, but the association held in homes with low evening ratios, as expected under LED light. Across wavebands, whose descriptors share channels and are descriptive only, estimates tilted toward long wavelengths, so the association may reflect spectral balance rather than NIR alone. The association held with the evening descriptor in the same model, but the daytime and evening estimates did not differ significantly, so these data do not separate daylight from electric light. Daylight access, window glass, and nearby vegetation, all of which shift the ratio, vary with housing, neighborhood, and socioeconomic position, each of which may affect eye health through other paths. Education, sex, race, ethnicity, body mass index, blood pressure, and daily steps did not alter the estimate, but income and time outdoors were unavailable, so residual confounding remains plausible: an E-value of 1.3 (1.1 for the confidence limit) [42] means that modest unmeasured confounding could explain the association. The association could also run the other way if people with poorer vision or health switch on lamps or close blinds during the day, which can lower the ratio. The differing slopes for contrast sensitivity and acuity argue against reverse causation through acuity loss, but early cataract and early retinal disease lower contrast sensitivity before acuity [40]. A stronger association with reported retinal disease, from a split chosen after the results, would fit reverse causation as well as a larger effect where visual function has begun to decline.

### Magnitude and relation to intervention studies

The estimated difference per IQR (0.012 log units) is about one-third of one chart letter (0.04 log units) and one-tenth or less of the chart’s retest limits (±0.12 to ±0.20 log units) [43, 44], so it is not meaningful for an individual. It matched a 3.7-year cross-sectional age difference, a shift that may matter more across a population than for any one person. A squared term gave no evidence of curvature, but the pattern across quarters was not monotonic, so we do not claim a dose-response relation. In older U.S. adults, each 0.1 log unit lower binocular contrast sensitivity carried 12% higher odds of incident self-reported visual disability [1]. This does not establish a health benefit from a difference of this size. Intervention studies used 590 nm to 850 nm optical radiation at defined doses [25–28, 45]. This sensor’s 910 nm channel captures longer NIR wavelengths, and the unscaled measurements cannot compare everyday exposure with those doses. Most of those studies had color contrast or acuity as their main outcome. In the sham-controlled LIGHTSITE III trial, Mars contrast sensitivity, with baseline means of 1.35 and 1.27 log units, did not differ between groups [27, 45]. That trial gave PBM in sessions of under 5 minutes per eye, nine every 4 months [45], not home light over hours each day, so the effects are not comparable.

### Strengths and limitations

Strengths include objective multispectral measurement in homes, including a 910 nm channel, at cohort scale; photopic and mesopic contrast sensitivity; and reporting of every estimate from the final specification in this release, null or not.

The limitations are considerable. The design is cross-sectional. The analysis was exploratory and not preregistered, and about 20 analyses preceded the final specification, so the estimate could be inflated. The channels are uncalibrated relative signals, the sensor was not checked against a reference instrument, and its gain and full scale are undocumented, so clipping could not be assessed. Repeatability was assessed only between halves of one deployment, which shares sensor, room, and season, so it is likely optimistic. The sensor measured one room for about 10 days, not personal or lifetime exposure, and time outdoors or away from home was not measured. Recording began at the eye examination, so treating it as habitual exposure assumes stable home light. Health conditions were self-reported, and retinal images were not graded for this analysis. AI-READI did not record lens status. Its self-reported cataract item cannot separate a current cataract from past cataract surgery, and both lens opacity and an intraocular lens can affect contrast sensitivity. Race and ethnicity were self-reported and grouped into five categories that combine small groups, so adjustment cannot address differences within those groups. Signed refractive error and income were unavailable for adjustment. The 11% of participants not analyzed, most for too few eligible recording days, were of similar age but more often from Birmingham and more often had insulin-dependent diabetes (Online Resource 7). The cohort is enriched for diabetes, which may limit generalizability.

### Next steps

Two items are required before this association can support any recommendation. First, the descriptor must be qualified against prespecified technical criteria: agreement with a reference spectroradiometer, repeatability across deployments, comparability across devices, and robustness to signal level and data loss. Second, the association and site difference must be tested in independent participants. AI-READI’s final release adds participants not included here. A preliminary analysis of that entire release, which includes the participants studied here, gave a smaller overall estimate that was not statistically significant, while the association at the Pacific sites held. Replication would establish reproducibility, not causation. A prospective study should follow, enriched for retinal disease and poorer vision, such as macular degeneration [27–29] or diabetic retinopathy. Such people were few here (10% of participants reported retinal disease, and 6% of eyes saw worse than 20/40), so only differences about twice the main estimate or larger were detectable (Online Resource 9).

## Conclusions

In pooled data from three U.S. sites, a higher NIR-to-visible ratio of daytime home light was associated with slightly better contrast sensitivity, matching a 3.7-year cross-sectional age difference, but not with visual acuity. The finding does not show that increasing the ratio, or adding NIR light, improves contrast sensitivity. It gives a specific hypothesis to test in independent participants with a qualified exposure measure.

Values are No. (%) unless stated. Interval from vision testing to sensor deployment: median 0 days (IQR 0 to 0; range −10 to 49) among the 2,226 participants in the full release with both dates, since the sensor was issued at the study visit. Counts of 0.00 values are also for the full release. Of the 9 photopic eyes, 7 belonged to the analytic sample. Sex and race and ethnicity are self-reported, from AI-READI’s controlled-access tier, with none missing. <10 means fewer than 10 participants, and — means withheld so that a cell under 10 cannot be worked out from the totals. Visual acuity is each eye’s letter score (85 letters = 20/20), in the 4,016 of the 4,040 eyes with a score. SD, standard deviation; IQR, interquartile range.

Linear regression on both eyes; errors clustered on participant. Adjusted models include age, site, and season; “fully adjusted” adds cataract, other eye disease, education and hypertension.

Estimates are per IQR of the daytime descriptor, except the evening row, which is per IQR of the evening descriptor (1.447 natural-log units, a 4.25-fold difference in the ratio). The three-site rows are joint tests that the Seattle, San Diego, and Birmingham slopes are equal, so they have no single estimate. The Tobit rows come from left-censored regression that treats the seven eyes scored 0.00 as below the chart’s lowest score, 0.04 (Online Resource 8). CI, confidence interval; IQR, interquartile range.

## Supporting information

Online Resources 1-9

## Data Availability

The data analyzed in this study are from AI-READI release 3.0.0 (https://doi.org/10.60775/fairhub.3). AI-READI data are available to approved researchers through FAIRhub (https://fairhub.io) under the AI-READI Data License Agreement. FAIRhub provides only the current release. Sex and race and ethnicity come from AI-READI's controlled-access tier, available to approved researchers under a separate data use agreement. The authors cannot share participant-level data.

## Acknowledgements

This research was supported in part by an unrestricted departmental funding grant from Research to Prevent Blindness (New York, New York) and by the Malcolm M. Marquis MD Endowed Fund for Innovation. AI-READI is supported by the National Institutes of Health Bridge2AI program (award OT2OD032644). The AI-READI data are licensed by Washington University in St. Louis under the AI-READI Data License Agreement, version 2.0.

## Statements and Declarations

### Author Contributions

Dong-Wouk Park conceived and designed the study and obtained funding. All authors contributed to the analysis or interpretation of the data. Dong-Wouk Park and Wendy Xie performed the statistical analyses, and Dong-Wouk Park ran the controlled-access analysis. Alina N. Ferguson, Wendy Xie, and Dong-Wouk Park drafted the manuscript, and all authors critically revised it. All authors read and approved the final manuscript.

### Ethics Approval

The Oregon Health & Science University Institutional Review Board determined that this secondary analysis of de-identified data is not human research (STUDY00030755, September 21, 2026, and STUDY00030815, October 2, 2026, which covers the controlled-access variables). This study was performed in line with the principles of the Declaration of Helsinki.

### Consent to Participate

Informed consent was obtained from all AI-READI participants before participation, under approval by the University of Washington Institutional Review Board, on which the other sites relied. Participants consented to data sharing for research.

### Consent to Publish

Not applicable.

### Code Availability

The analysis code is available from the corresponding author on reasonable request.

