## Supplementary material for "Daytime near-infrared-to-visible light ratio at home and contrast sensitivity": Online Resources 1-9

Email: padon@ohsu.edu

### Online Resource 1. Supplementary methods and results

#### Methods

Because this analysis was not preregistered, we conducted three additional analyses to assess the robustness and specificity of our findings: a lamp-lit evening period, the specificity of the association across visible wavelengths, and 21 other health measures.

The 2,030 participants’ homes were measured with 191 sensors, a median of 10 homes per sensor. Each file’s metadata describes the device model, hardware version 1.0.0, firmware version 1.2.4, a device identifier, and the room the sensor was placed in [1]. The documentation does not include any verified conversion into physical units, specifics about gain, integration time, or spectral sensitivity per channel. Thus, all descriptors are instrument-defined relative signals.

For the environmental sensors, removing or varying the low-signal floor left the IQR (1.35 vs. 1.37) and home rankings (rank correlation at least 0.97) essentially unchanged.

Additional sensitivity analyses considering data coverage, different low-signal thresholds, and measurement periods were conducted. Data coverage was calculated as the number of valid recordings per day divided by 7,200 possible recordings. Recordings below the low-signal threshold were considered present but not retained. In this data coverage sensitivity analysis, the primary regression coefficient was re-estimated under two alternative day-coverage criteria: 1) at least 70% of expected recordings present and at least 50% retained for at least 7 days per home (70%/50% rule); 2) at least 50% present and at least 50% retained for at least 7 days per home (50%/50% rule). The primary regression coefficient was re-estimated under the low-signal exclusion thresholds at 1 and at 5 sensor increments separately instead of the primary threshold of 3. The coefficient was re-estimated for a midday period (10:00-15:00) that is daylit year-round at all three sites, to exclude the influence of electric-lighting-dominant hours in winter in the fixed 08:00-18:00 primary measurement period. Additionally, the association was examined using the evening home NIR-to-visible ratio (20:00-24:00), a time period when electric light predominates, as a descriptive comparison of lamp-lit hours.

As exploratory comparisons, the NIR-to-visible ratio was also examined for associations with 21 other health measures: HbA1c, body mass index, and systolic blood pressure, standardized, and 18 self-reported conditions. These person-level models are adjusted for age, site, and season, with logistic regression for conditions and false discovery rate (FDR) control across the 21 outcomes (Online Resource 5).

Each visible-band descriptor was entered in its own fully adjusted linear regression model. To control the FDR and account for multiple testing, the Benjamini-Hochberg procedure was applied to all nine exposure measures (the NIR descriptor and 8 visible-band descriptors).

To separate the contribution of the NIR and visible light components, the log 910 nm signal and the log summed visible signal were examined as individual exposures in separate regression models, and simultaneously in another model.

### Results

Because nearly every sensor served a single site, sites and devices cannot be separated. No detectable between-sensor variability was observed at any of the three sites (63–68 sensors per site).

Daytime coverage was nearly complete (median 7,198 of 7,200 possible readings per day), with a median of 0 readings per day below the low-signal threshold. 2,025 of the 2,069 homes (97.9%) had at least 7 days with at least 70% of readings present, and 1,928 (93.2%) additionally had at least 50% of readings above the low-signal threshold (Online Resource 4); the homes that fell short were the darkest rooms.

In most homes, daytime NIR appears to come largely from daylight. Compared with the lamps-on late evening (21:00-01:00) period, the midday (11:00-15:00) 910 nm signal was a median of 15-fold greater compared with 3.4-fold greater for summed visible light. This comparison used 21:00-01:00, when electric light dominates at every site, and 11:00-15:00, rather than the 20:00-24:00 and 10:00-15:00 periods of the evening and midday descriptors. The greater change in NIR occurred in 82% of 1,988 homes. Each channel was compared with itself, cancelling constant gains. Birmingham’s mean daytime ratio was 0.40 natural-log units (95% CI 0.31 to 0.48) above Seattle’s, whereas its mean 20:00-24:00 ratio did not differ (-0.05, 95% CI -0.23 to 0.13). The medians in Table 1 differ by more (0.51) because the distributions are skewed.

In Seattle homes recorded in summer, a median of 48% of the usable 20:00-24:00 sensor readings came before civil dusk, against 6% and 7% in San Diego and Birmingham summers. Starting the evening at civil dusk when it fell after 20:00 left the estimate essentially unchanged: 0.005 (95% CI -0.002 to 0.011), against 0.006 (95% CI -0.002 to 0.013) for the fixed window, in the same 1,487 participants, those whose homes qualified under every evening window tested.

Ratios built from weekdays-only and from weekends-only measurements agreed closely (intraclass correlation 0.91, 95% CI 0.90 to 0.93) and gave similar estimates in the same 2,016 participants (0.012 and 0.010).

Descriptors computed from odd- versus even-numbered days agreed closely at every site: 0.960 in Seattle, 0.962 in San Diego, and 0.933 in Birmingham (intraclass correlation 0.953, 95% CI 0.942-0.962).

The association between contrast sensitivity and NIR-to-visible ratio also remained after applying the stricter 70%/50% data coverage rule (participants: 1,890, estimate: 0.013; 95% CI, 0.004-0.023); with different low-signal threshold at 1 and at 5 increments instead of 3 (estimate: 0.011-0.013), and with the midday-only period, (participants: 1,996; estimate: 0.012, 95% CI, 0.003-0.022).

For the evening descriptor (20:00-24:00), the estimate in 1,571 participants was smaller, with an interval that included zero (0.005; 95% CI -0.003 to 0.012) (Table 2). An evening descriptor met the eligibility rule in 1,603 of the 2,231 homes (72%), compared with 2,069 (93%) for the daytime descriptor, and its IQR was 1.447 natural-log units. Across the visible bands, blue-green descriptors were inversely associated with contrast sensitivity, although it only remained significant after FDR control at 515 nm (-0.009; 95% CI -0.014 to -0.003, $q=0.019$). The 680 nm descriptor showed a significant positive association before FDR control (0.008, 95% CI 0.001 to 0.015, $q=0.069$) but not after (Online Resource 2). Of 21 other health measures, two were nominally associated with the NIR-to-visible ratio: other heart conditions ($p=0.007$) and urinary problems ($p=0.016$); none remained after FDR control (Online Resource 5).

#### Online Resource 2. Associations by waveband

| Descriptor | Estimate (95% CI) | p-value | q |
| --- | --- | --- | --- |
| Near-infrared-to-visible ratio (910 nm) | 0.0119 (0.0029 to 0.0208) | 0.009 | 0.041 |
| 415 nm | 0.0017 (-0.0049 to 0.0084) | 0.61 | 0.61 |
| 445 nm | -0.0059 (-0.0116 to -0.0003) | 0.038 | 0.069 |
| 480 nm | -0.0055 (-0.0108 to -0.0003) | 0.038 | 0.069 |
| 515 nm | -0.0087 (-0.0142 to -0.0031) | 0.002 | 0.019 |
| 555 nm | -0.0054 (-0.0120 to 0.0013) | 0.11 | 0.17 |
| 590 nm | 0.0031 (-0.0019 to 0.0081) | 0.23 | 0.25 |
| 630 nm | 0.0040 (-0.0017 to 0.0096) | 0.17 | 0.21 |
| 680 nm | 0.0078 (0.0010 to 0.0145) | 0.024 | 0.069 |

Each descriptor in its own fully adjusted model, photopic contrast sensitivity, per IQR of that descriptor. q = Benjamini–Hochberg false discovery rate (FDR) across the nine descriptors.

#### Online Resource 3. Handling of the seven photopic values of 0.00 in the analytic sample

| Handling | Pooled | Pacific sites | Birmingham | Site interaction p-value |
| --- | --- | --- | --- | --- |
| Excluded, no letter read (primary analysis) | 0.012 (0.003 to 0.021) | 0.022 (0.011 to 0.032) | -0.006 (-0.023 to 0.011) | 0.005 |
| Kept as scores of 0.00 | 0.015 (0.005 to 0.025) | 0.021 (0.010 to 0.031) | 0.007 (-0.014 to 0.028) | 0.25 |
| Participants with a 0.00 dropped | 0.012 (0.003 to 0.021) | 0.022 (0.012 to 0.032) | -0.008 (-0.025 to 0.009) | 0.003 |

#### Online Resource 4. Robustness of the fully adjusted photopic estimate

| Model | Estimate, log units (95% CI) | p-value | Participants |
|---|---|---|---|
| Fully adjusted, HbA1c-complete sample | 0.013 (0.004 to 0.022) | 0.005 | 1,975 |
| + diabetes group | 0.013 (0.004 to 0.022) | 0.004 | 1,975 |
| + HbA1c | 0.014 (0.005 to 0.023) | 0.003 | 1,975 |
| + diabetes group and HbA1c | 0.014 (0.005 to 0.023) | 0.003 | 1,975 |
| Errors clustered on sensor (191 sensors) | 0.012 (0.003 to 0.021) | 0.010 | 2,030 |
| Sensor fixed effects (within-device) | 0.011 (0.001 to 0.020) | 0.025 | 2,030 |
| Descriptor from days with ≥70% of readings present and ≥50% retained, ≥7 days | 0.013 (0.004 to 0.023) | 0.006 | 1,890 |
| Descriptor from days with ≥50% of readings present and ≥50% retained, ≥7 days | 0.013 (0.004 to 0.023) | 0.006 | 1,902 |
| ≥9 eligible days | 0.012 (0.003 to 0.021) | 0.010 | 1,957 |
| Low-signal floor, 1 increment | 0.011 (0.002 to 0.020) | 0.015 | 2,044 |
| Low-signal floor, 5 increments | 0.013 (0.004 to 0.022) | 0.006 | 2,022 |
| Midday period, 10:00-15:00 | 0.012 (0.003 to 0.022) | 0.010 | 1,996 |
| ln(910 nm signal) alone | 0.009 (0.001 to 0.017) | 0.026 | 2,030 |
| ln(visible signal) alone | 0.004 (-0.005 to 0.012) | 0.39 | 2,030 |
| Both together: ln(910 nm) | 0.016 (0.003 to 0.030) | 0.017 | 2,030 |
| Both together: ln(visible) | -0.010 (-0.023 to 0.004) | 0.17 | 2,030 |

Diabetes stages are fitted on the 1,975 participants with HbA1c; the coverage rows rebuild the descriptor from days meeting the stated rule before re-aggregation. Each estimate is per IQR of the descriptor or signal named in its row.

#### Online Resource 5. Exploratory comparisons with other health measures, not formal negative controls

| Outcome | Effect | p-value | q |
|---|---|---|---|

| | | | |
|---|---|---|---|
| HbA1c (SD) | 0.058 | 0.076 | 0.40 |
| Body mass index (SD) | 0.003 | 0.92 | 0.92 |
| Systolic blood pressure (SD) | -0.029 | 0.34 | 0.71 |
| Other heart conditions (OR) | 0.77 | 0.007 | 0.15 |
| Urinary problems (OR) | 1.22 | 0.016 | 0.16 |
| Digestive problems (OR) | 1.17 | 0.057 | 0.40 |
| High blood cholesterol (OR) | 0.93 | 0.25 | 0.71 |
| Hearing impairment (OR) | 0.89 | 0.24 | 0.71 |
| Mild cognitive impairment (OR) | 1.25 | 0.27 | 0.71 |
| Fall in past 12 months (OR) | 0.91 | 0.28 | 0.71 |
| Arthritis (OR) | 1.07 | 0.33 | 0.71 |
| Obesity (OR) | 1.06 | 0.40 | 0.77 |
| Other neurological conditions (OR) | 0.92 | 0.47 | 0.82 |
| Osteoporosis (OR) | 1.07 | 0.54 | 0.82 |
| Cancer, any type (OR) | 1.06 | 0.55 | 0.82 |
| Circulation problems (OR) | 1.06 | 0.62 | 0.83 |
| Any other diagnosed condition (OR) | 0.98 | 0.74 | 0.83 |
| Heart attack (OR) | 1.05 | 0.75 | 0.83 |
| Stroke (OR) | 0.96 | 0.78 | 0.83 |
| Kidney problems (OR) | 0.97 | 0.78 | 0.83 |
| Chronic pulmonary problems (OR) | 0.98 | 0.79 | 0.83 |

Person-level models adjusted for age, site and season, per IQR of the descriptor. Continuous outcomes in standard deviations; conditions as odds ratios. q = FDR across 21 outcomes.

#### Online Resource 6. Adjustment for sex, race and ethnicity

| Analysis | Original model | + sex | + sex, race and ethnicity | p-value (last model) |
|---|---|---|---|---|
| Photopic: fully adjusted (primary) | 0.0119 (0.0029 to 0.0208) | 0.0118 (0.0029 to 0.0207) | 0.0116 (0.0026 to 0.0205) | 0.011 |

| | | | | |
|---|---|---|---|---|
| Seattle | 0.0213 (0.0101 to 0.0325) | 0.0215 (0.0103 to 0.0328) | 0.0206 (0.0093 to 0.0320) | <0.001 |
| San Diego | 0.0228 (0.0045 to 0.0410) | 0.0231 (0.0048 to 0.0414) | 0.0230 (0.0050 to 0.0409) | 0.012 |
| Pacific sites combined | 0.0216 (0.0114 to 0.0319) | 0.0216 (0.0114 to 0.0319) | 0.0213 (0.0110 to 0.0315) | <0.001 |
| Birmingham | -0.0062 (-0.0231 to 0.0107) | -0.0061 (-0.0232 to 0.0110) | -0.0060 (-0.0229 to 0.0110) | 0.490 |
| Birmingham minus Pacific (product term) | -0.0275 (-0.0466 to -0.0084) | -0.0276 (-0.0467 to -0.0085) | -0.0279 (-0.0469 to -0.0088) | 0.004 |
| Three-site model: Birmingham minus mean of Seattle and San Diego | -0.0275 (-0.0469 to -0.0082) | -0.0276 (-0.0470 to -0.0082) | -0.0280 (-0.0474 to -0.0087) | 0.005 |
| Adjusted for diabetes group and HbA1c | 0.0136 (0.0046 to 0.0226) | 0.0137 (0.0047 to 0.0227) | 0.0135 (0.0045 to 0.0225) | 0.003 |
| Errors clustered on sensor | 0.0119 (0.0029 to 0.0208) | 0.0118 (0.0029 to 0.0208) | 0.0116 (0.0026 to 0.0205) | 0.011 |
| Sensor fixed effects | 0.0106 (0.0014 to 0.0198) | 0.0105 (0.0013 to 0.0198) | 0.0103 (0.0011 to 0.0195) | 0.028 |
| Age 40–59 | 0.0090 (-0.0027 to 0.0206) | 0.0091 (-0.0025 to 0.0207) | 0.0089 (-0.0026 to 0.0204) | 0.129 |
| Age 60 and older | 0.0137 (0.0004 to 0.0271) | 0.0137 (0.0004 to 0.0271) | 0.0133 (-0.0002 to 0.0267) | 0.053 |
| Age product term, per 10 years | -0.0010 (-0.0089 to 0.0069) | -0.0010 (-0.0088 to 0.0069) | -0.0009 (-0.0088 to 0.0070) | 0.825 |
| 0.00 scores kept: all sites | 0.0153 (0.0054 to 0.0252) | 0.0152 (0.0053 to 0.0250) | 0.0148 (0.0050 to 0.0246) | 0.003 |
| 0.00 scores kept: Birmingham minus Pacific | -0.0134 (-0.0363 to 0.0095) | -0.0138 (-0.0366 to 0.0090) | -0.0141 (-0.0368 to 0.0086) | 0.223 |
| Participants with a 0.00 dropped: all sites | 0.0115 (0.0026 to 0.0205) | 0.0115 (0.0026 to 0.0204) | 0.0113 (0.0023 to 0.0202) | 0.013 |
| Participants with a | -0.0292 (-0.0482 | -0.0292 (-0.0483 | -0.0295 (-0.0485 | 0.002 |

| | | | | |
|---|---|---|---|---|
| 0.00 dropped: Birmingham minus Pacific | to -0.0101) | to -0.0101) | to -0.0104) | |
| Evening (20:00-24:00) descriptor | 0.0049 (-0.0027 to 0.0124) | 0.0047 (-0.0028 to 0.0123) | 0.0048 (-0.0027 to 0.0124) | 0.209 |

Estimates per IQR of the daytime near-infrared-to-visible ratio, in log units (95% CI), in the original model, with sex added, and with sex and race and ethnicity added (White as reference). The evening row is per IQR of the evening descriptor. p-values are for the last model. Sex and race and ethnicity are self-reported, from AI-READI’s controlled-access tier.

#### Online Resource 7. Further analyses: sensor room, quarters of the descriptor, one observation per participant, visual acuity, exclusions, and near-normal vision by site

Five analyses that were scripted before they were run, and the near-normal vision subgroup by site. The script first reproduced the counts and the primary, site, and evening estimates reported in the manuscript. Estimates are differences in photopic contrast sensitivity, in log units, per IQR of the daytime descriptor (1.37 natural-log units), with 95% CIs, unless a row states another unit.

##### a. Participants at each step, and the room where the sensor sat, by site

| | All | Seattle | San Diego | Birmingham |
| --- | --- | --- | --- | --- |
| Participants in release 3.0.0 | 2,280 | 798 | 682 | 800 |
| With a home sensor file | 2,231 | 788 | 662 | 781 |
| With a daytime descriptor (7 or more eligible days) | 2,069 | 755 | 622 | 692 |
| Analyzed (photopic score and complete covariates) | 2,030 | 742 | 611 | 677 |
| Not analyzed, No. (% of release) | 250 (11%) | 56 (7%) | 71 (10%) | 123 (15%) |
| Sensor file but no descriptor, No. (% of files) | 162 (7%) | 33 (4%) | 40 (6%) | 89 (11%) |
| Room of the sensor, analyzed participants, No. (%) | | | | |
| Living room | 911 (45%) | 367 (49%) | 210 (34%) | 334 (49%) |
| Bedroom | 835 (41%) | 226 (30%) | 342 (56%) | 267 (39%) |
| Office | 141 (7%) | 79 (11%) | 41 (7%) | 21 (3%) |
| Other | 143 (7%) | 70 (9%) | 18 (3%) | 55 (8%) |

An eligible day has at least 50 retained readings between 08:00 and 18:00. Of the 162 homes with a sensor file and no descriptor, 12 had no eligible day, 81 had 1 to 3, and 69 had 4 to 6. A further 39 participants had a descriptor but lacked a covariate or a photopic score. The 2,030 analyzed participants had 4,060 eyes, of which 4,040 were analyzed, 7 scored 0.00, and 13 had no photopic score (all 13 in Seattle or San Diego). By diabetes group, the participants not analyzed were 70 of 776 without diabetes (9%), 50 of 560 with prediabetes or lifestyle-controlled diabetes (9%), 85 of 686 on oral or non-insulin injectable medication (12%), and 45 of 258 with insulin-dependent diabetes (17%). Mean age was 60.8 years (SD 11.2) in analyzed participants and 61.5 years (SD 11.5) in those not analyzed. The median recording length was 10.5 days in all homes and 10.6 days in analyzed homes, and analyzed homes had a median of 11 eligible days. Rooms were grouped from the sensor location recorded in the release’s environmental sensor manifest, and kitchens and dining rooms are counted as other. Room differed by site (chi-square 126.0 on 6 degrees of freedom, $p<0.001$). The median descriptor (25th to 75th percentile) was -0.92 (-1.70 to -0.40) in living rooms, -1.00 (-1.90 to -0.42) in bedrooms, -1.31 (-2.01 to -0.83) in offices, and -1.03 (-1.57 to -0.52) in other rooms.

##### b. Photopic contrast sensitivity by quarter of the daytime descriptor

| Quarter (median ratio relative to the lowest quarter) | Participants | Adjusted mean, log units (95% CI) | Difference from lowest quarter (95% CI) | p-value |
| --- | --- | --- | --- | --- |
| 1 (1.0×) | 508 | 1.5585 (1.5461 to 1.5709) | Reference | |
| 2 (2.8×) | 507 | 1.5702 (1.5568 to 1.5836) | 0.0117 (-0.0063 to 0.0297) | 0.202 |
| 3 (5.4×) | 507 | 1.5864 (1.5748 to 1.5980) | 0.0279 (0.0110 to 0.0447) | 0.001 |
| 4 (10.0×) | 508 | 1.5707 (1.5582 to 1.5832) | 0.0121 (-0.0057 to 0.0300) | 0.182 |

Quarters of the home descriptor among the 2,030 analyzed participants, with cut points at -1.80, -1.00, and -0.43 natural-log units and medians of -2.39, -1.37, -0.71, and -0.09. The model is the fully adjusted model on both eyes, with the descriptor in quarters and errors clustered on participant. Adjusted means are predictions with the other covariates at their sample means. The trend, the squared term, and the site-specific results are in part c.

##### c. Estimates

| Analysis | Estimate (95% CI) | p-value | Participants |
| --- | --- | --- | --- |
| **Room of the sensor** | | | |
| Primary model, for comparison | 0.0119 (0.0029 to 0.0208) | 0.009 | 2,030 |
| Room added as a covariate | 0.0122 (0.0033 to 0.0212) | 0.007 | 2,030 |
| Living rooms only | 0.0092 (-0.0035 to 0.0219) | 0.157 | 911 |
| Bedrooms only | 0.0194 (0.0049 to 0.0339) | 0.009 | 835 |
| Offices only | -0.0059 (-0.0305 to 0.0188) | 0.640 | 141 |
| Other rooms only | 0.0109 (-0.0262 to 0.0480) | 0.566 | 143 |

| | | | |
|---|---|---|---|
| Birmingham minus Pacific (product term), for comparison | -0.0275 (-0.0466 to -0.0084) | 0.005 | 2,030 |
| Birmingham minus Pacific, room added | -0.0285 (-0.0476 to -0.0094) | 0.003 | 2,030 |
| Descriptor, Birmingham minus Seattle, natural-log units | 0.3871 (0.2889 to 0.4853) | <0.001 | 2,030 |
| Descriptor, Birmingham minus Seattle, room added | 0.3728 (0.2745 to 0.4711) | <0.001 | 2,030 |
| **Descriptor in quarters** | | | |
| Trend per quarter | 0.0054 (-0.0002 to 0.0111) | 0.060 | 2,030 |
| Squared term added to the primary model | -0.0033 (-0.0126 to 0.0059) | 0.482 | 2,030 |
| Pacific sites: highest minus lowest quarter | 0.0296 (0.0091 to 0.0501) | 0.005 | 1,353 |
| Pacific sites: trend per quarter | 0.0111 (0.0047 to 0.0176) | <0.001 | 1,353 |
| Birmingham: highest minus lowest quarter | -0.0185 (-0.0522 to 0.0153) | 0.283 | 677 |
| Birmingham: trend per quarter | -0.0049 (-0.0159 to 0.0060) | 0.378 | 677 |
| **One observation per participant** | | | |
| Better eye | 0.0113 (0.0035 to 0.0192) | 0.005 | 2,030 |
| Worse eye | 0.0128 (0.0013 to 0.0243) | 0.029 | 2,030 |
| Mean of the eyes | 0.0121 (0.0031 to 0.0211) | 0.009 | 2,030 |
| Better eye, median regression | 0.0089 (0.0019 to 0.0181) | — | 2,030 |
| Better eye, Huber robust regression | 0.0097 (0.0027 to 0.0167) | 0.007 | 2,030 |
| Better eye, Pacific sites | 0.0206 (0.0118 to 0.0294) | <0.001 | 1,353 |
| Better eye, Birmingham | -0.0051 (-0.0209 to 0.0106) | 0.522 | 677 |
| Better eye, Birmingham minus Pacific | -0.0258 (-0.0432 to -0.0084) | 0.004 | 2,030 |
| **Near-normal vision (≥80 letters both eyes, no eye disease), both eyes** | | | |
| All sites, for comparison | 0.0134 (0.0041 to 0.0226) | 0.005 | 880 |

| | | | |
|---|---|---|---|
| Pacific sites | 0.0133 (0.0036 to 0.0231) | 0.007 | 561 |
| Birmingham | 0.0146 (-0.0044 to 0.0336) | 0.132 | 319 |
| Birmingham minus Pacific | -0.0020 (-0.0230 to 0.0191) | 0.855 | 880 |
| **Visual acuity as a comparison outcome** | | | |
| Acuity, letters | -0.0059 (-0.4736 to 0.4618) | 0.980 | 2,019 |
| Acuity, standard deviations | -0.0007 (-0.0523 to 0.0510) | 0.980 | 2,019 |
| Contrast sensitivity, standard deviations | 0.0640 (0.0148 to 0.1132) | 0.011 | 2,019 |
| Contrast sensitivity adjusted for acuity, log units | 0.0115 (0.0037 to 0.0194) | 0.004 | 2,019 |
| Acuity, Pacific sites, letters | 0.1984 (-0.3730 to 0.7699) | 0.496 | Withheld |
| Acuity, Birmingham, letters | -0.3515 (-1.1524 to 0.4494) | 0.390 | Withheld |

Models carry the covariates of the fully adjusted model, without the site term in the Birmingham models and without the eye disease terms in the near-normal vision models. Models on both eyes have errors clustered on participant. Models with one observation per participant have heteroskedasticity-robust (HC3) errors, except median regression, whose interval is a percentile bootstrap from 500 resamples of participants, and Huber regression, whose interval comes from the robust linear model. The better and worse eyes are those with the higher and lower contrast sensitivity. A participant with one analyzed eye contributes that eye as the better eye, the worse eye, and the mean. The estimate did not differ detectably between rooms (chi-square 3.28 on 3 degrees of freedom, $p=0.351$). The squared term is the square of the centered, IQR-scaled descriptor. Site-specific quarter results use the pooled cut points. Each Birmingham minus Pacific row is the product term from one model of the participants at all sites, with shared covariate coefficients, so it need not equal the difference between the separate site rows. The two descriptor rows compare the homes of analyzed participants, adjusted for season, so they differ slightly from the comparison in Online Resource 1. Acuity is the photopic letter score of the same eye, and the acuity models use the 4,016 eyes of 2,019 participants with both scores, in which the SD was 9.1 letters for acuity and 0.179 log units for contrast sensitivity. Participant counts for the site-specific acuity models are withheld, because their difference from the site totals would be under 10. The near-normal rows come from a later scripted run that first reproduced the same counts and estimates.

### Online Resource 8. Further analyses: censored models, the site difference by vision, contrast sensitivity against acuity, the better eyes, years of age, signals, adjustment, period and lamp type, and sensor checks

Eighteen further analyses that were scripted before they were run, in a second run that first reproduced the counts and the primary, site, and evening estimates reported in the manuscript. Estimates are differences in photopic contrast sensitivity, in log units, per IQR of the daytime descriptor (1.37 natural-log units), with 95% CIs, unless a row states another unit.

#### a. Estimates

| Analysis | Estimate (95% CI) | p-value | Participants |
|---|---|---|---|
| **Seven eyes scored 0.00** | | | |
| Primary model, eyes scored 0.00 left out, for comparison | 0.0119 (0.0029 to 0.0208) | 0.009 | 2,030 |
| Tobit at 0.04, all sites | 0.0153 (0.0054 to 0.0251) | 0.002 | 2,030 |
| Tobit at 0.04, Birmingham minus Pacific (product term) | -0.0136 (-0.0364 to 0.0092) | 0.242 | 2,030 |
| Tobit at 0.04, Seattle (three-site model) | 0.0208 (0.0093 to 0.0323) | $<0.001$ | 2,030 |
| Tobit at 0.04, San Diego (three-site model) | 0.0189 (0.0000 to 0.0378) | 0.050 | 2,030 |
| Tobit at 0.04, Birmingham (three-site model) | 0.0064 (-0.0139 to 0.0267) | 0.537 | 2,030 |
| Tobit at 0.04, three sites, test of equal slopes | — | 0.473 | 2,030 |
| Tobit at 0.00, all sites | 0.0154 (0.0055 to 0.0253) | 0.002 | 2,030 |
| Tobit at 0.00, Birmingham minus Pacific (product term) | -0.0132 (-0.0362 to 0.0098) | 0.259 | 2,030 |
| Tobit at 0.00, three sites, test of equal slopes | — | 0.496 | 2,030 |
| Least squares, 0.00 kept as values, all sites | 0.0153 (0.0054 to 0.0252) | 0.002 | 2,030 |
| Least squares, 0.00 kept as values, Birmingham minus Pacific | -0.0134 (-0.0363 to 0.0095) | 0.251 | 2,030 |
| **Site difference by vision and by participant, eyes scored 0.00 left out** | | | |

| | | | |
|---|---|---|---|
| Outside the near-normal vision subgroup, Seattle | 0.0401 (0.0190 to 0.0612) | <0.001 | 384 |
| Outside the subgroup, San Diego | 0.0218 (-0.0049 to 0.0486) | 0.109 | 408 |
| Outside the subgroup, Birmingham | -0.0221 (-0.0486 to 0.0045) | 0.103 | 358 |
| Outside the subgroup, Birmingham minus Pacific | -0.0476 (-0.0777 to -0.0176) | 0.002 | 1,150 |
| Outside the subgroup, three sites, test of equal slopes | — | 0.002 | 1,150 |
| One model: site difference outside the subgroup | -0.0484 (-0.0782 to -0.0186) | 0.001 | 2,030 |
| One model: site difference within the subgroup | -0.0007 (-0.0218 to 0.0204) | 0.945 | 2,030 |
| One model: within minus outside (three-way product term) | 0.0476 (0.0111 to 0.0842) | 0.011 | 2,030 |
| Product term, leaving out one participant at a time (range) | -0.0296 to -0.0254 | — | 2,030 |
| Product term without the 10 most influential participants | -0.0299 (-0.0466 to -0.0132) | <0.001 | 2,020 |
| **Worse eye, scores of 0.00 kept as values** | | | |
| All sites | 0.0191 (0.0053 to 0.0329) | 0.007 | 2,030 |
| Birmingham minus Pacific (product term) | -0.0005 (-0.0335 to 0.0326) | 0.978 | 2,030 |
| Seattle | 0.0211 (0.0074 to 0.0348) | 0.002 | 742 |
| San Diego | 0.0189 (-0.0083 to 0.0462) | 0.174 | 611 |
| Birmingham | 0.0191 (-0.0125 to 0.0507) | 0.236 | 677 |
| **Contrast sensitivity against acuity, same eyes, standard deviations per IQR** | | | |
| Difference in slopes, contrast sensitivity minus acuity | 0.0646 (0.0123 to 0.1170) | 0.016 | 2,019 |
| **Best-seeing eyes and refraction** | | | |

| | | | |
|---|---|---|---|
| Eyes with both refraction values, fully adjusted | 0.0113 (0.0024 to 0.0201) | 0.012 | 2,007 |
| Same eyes, + unsigned sphere and cylinder | 0.0111 (0.0023 to 0.0199) | 0.013 | 2,007 |
| Better eye (higher contrast sensitivity), no reported eye disease, ≥85 letters in it | 0.0035 (-0.0052 to 0.0121) | 0.435 | 775 |
| Same, participants with refraction values | 0.0034 (-0.0053 to 0.0122) | 0.441 | Withheld |
| Same, + unsigned sphere and cylinder | 0.0035 (-0.0053 to 0.0123) | 0.434 | Withheld |
| Same, + refraction, Seattle | 0.0015 (-0.0107 to 0.0138) | 0.807 | Withheld |
| Same, + refraction, San Diego | 0.0234 (0.0015 to 0.0452) | 0.036 | Withheld |
| Same, + refraction, Birmingham | -0.0006 (-0.0158 to 0.0147) | 0.941 | Withheld |
| **Size in years of age** | | | |
| Age, per decade, fully adjusted model | -0.0322 (-0.0391 to -0.0253) | <0.001 | 2,030 |
| Estimate per IQR, in years of age | 3.7 (0.8 to 6.6) | — | 2,030 |
| **Signals and wavebands** | | | |
| ln(910 nm), joint model, per natural-log unit | 0.0082 (0.0014 to 0.0149) | 0.017 | 2,030 |
| ln(visible), joint model, per natural-log unit | -0.0050 (-0.0120 to 0.0021) | 0.167 | 2,030 |
| Sum of the two (0 if equal and opposite) | 0.0032 (-0.0011 to 0.0075) | 0.142 | 2,030 |
| Exact model: descriptor, with ln(visible) in the model | 0.0136 (0.0044 to 0.0228) | 0.004 | 2,030 |
| Exact model: ln(visible), per natural-log unit (0 if equal and opposite) | 0.0035 (-0.0008 to 0.0078) | 0.114 | 2,030 |
| Ratio, per natural-log unit, for comparison | 0.0087 (0.0021 to 0.0152) | 0.009 | 2,030 |
| Ratio, with the 515 nm descriptor in the model | 0.0107 (0.0019 to 0.0195) | 0.018 | 2,030 |

| | | | |
|---|---|---|---|
| 515 nm descriptor, with the ratio in the model | -0.0080 (-0.0134 to -0.0025) | 0.004 | 2,030 |
| Daily-sum descriptor, per its own IQR | 0.0128 (0.0035 to 0.0220) | 0.007 | 2,030 |
| **Adjustment and form** | | | |
| Crude, no covariates | 0.0044 (-0.0058 to 0.0145) | 0.399 | 2,030 |
| Fully adjusted + diabetes group | 0.0121 (0.0033 to 0.0210) | 0.007 | 2,030 |
| Age as a restricted cubic spline | 0.0114 (0.0025 to 0.0203) | 0.012 | 2,030 |
| Site-by-season terms added | 0.0123 (0.0034 to 0.0212) | 0.007 | 2,030 |
| Fully adjusted, participants with body mass index, blood pressure, and steps | 0.0092 (0.0006 to 0.0178) | 0.037 | 1,891 |
| + body mass index | 0.0091 (0.0005 to 0.0177) | 0.039 | 1,891 |
| + systolic blood pressure | 0.0091 (0.0005 to 0.0177) | 0.039 | 1,891 |
| + median daily steps, per 1,000 | 0.0090 (0.0004 to 0.0176) | 0.040 | 1,891 |
| + all three | 0.0089 (0.0003 to 0.0175) | 0.043 | 1,891 |
| Descriptor as a spline: 25th minus 10th percentile, log units | 0.0088 (-0.0019 to 0.0195) | 0.105 | 2,030 |
| 50th minus 10th percentile | 0.0189 (0.0048 to 0.0330) | 0.009 | 2,030 |
| 75th minus 10th percentile | 0.0222 (0.0059 to 0.0385) | 0.008 | 2,030 |
| 90th minus 10th percentile | 0.0211 (0.0045 to 0.0378) | 0.013 | 2,030 |
| 75th minus 25th percentile | 0.0133 (-0.0030 to 0.0297) | 0.109 | 2,030 |
| Nonlinear terms, joint test | — | 0.520 | 2,030 |
| **Period and lamp type** | | | |
| Daytime, participants with both descriptors | 0.0137 (0.0032 to 0.0242) | 0.010 | Withheld |
| Evening, same participants, per IQR of the evening descriptor | 0.0046 (-0.0030 to 0.0122) | 0.232 | Withheld |
| Both in one model: daytime | 0.0129 (0.0021 to 0.0237) | 0.020 | Withheld |
| Both in one model: evening | 0.0026 (-0.0052 to 0.0104) | 0.508 | Withheld |
| Both in one model: daytime minus evening | 0.0103 (-0.0046 to 0.0251) | 0.175 | Withheld |

| | | | |
|---|---|---|---|
| Daytime, homes with LED-like evenings | 0.0136 (0.0021 to 0.0251) | 0.021 | Withheld |
| Daytime, homes with thermal evenings | 0.0145 (-0.0115 to 0.0406) | 0.275 | Withheld |
| **Mesopic contrast sensitivity by site** | | | |
| All sites, for comparison | 0.0107 (0.0002 to 0.0213) | 0.047 | 2,027 |
| Seattle | 0.0218 (0.0072 to 0.0364) | 0.003 | 742 |
| San Diego | 0.0111 (-0.0091 to 0.0312) | 0.282 | Withheld |
| Birmingham | 0.0031 (-0.0169 to 0.0231) | 0.764 | Withheld |
| Birmingham minus Pacific (product term) | -0.0164 (-0.0397 to 0.0068) | 0.166 | 2,027 |
| Three sites, test of equal slopes | — | 0.210 | 2,027 |
| **Sensor checks and participants not analyzed** | | | |
| Primary model, homes with a temperature reading | 0.0119 (0.0029 to 0.0208) | 0.009 | Withheld |
| + daytime rise in sensor temperature, per IQR | 0.0119 (0.0030 to 0.0208) | 0.009 | Withheld |
| Top tenth of the temperature rise left out | 0.0079 (-0.0008 to 0.0167) | 0.076 | 1,854 |
| Evening descriptor, split-half reliability, ICC(A,1) | 0.900 (0.877 to 0.920) | — | 1,703 homes |
| Analyzed minus not analyzed, age-adjusted photopic score, log units | 0.0178 (-0.0056 to 0.0412) | 0.137 | 2,270 |

The site difference held whenever the seven eyes scored 0.00 were left out, and it was smaller and not significant when they were kept, as values or as censored scores. With them left out, it arose outside the near-normal vision subgroup. Three sites estimate heterogeneity poorly, so the difference is unconfirmed, and a device difference between sites cannot be excluded, because sensors rarely moved between them.

Tobit models are left-censored linear regressions fitted by maximum likelihood on all 4,047 eyes of the 2,030 participants, with errors clustered on participant. An eye scored 0.00 is treated as at or below 0.04, the chart’s lowest score, or at or below 0.00 in the looser model. The top score was not censored, because fewer than 1% of eyes reached it. Site slopes come from one model with a slope for each site. The least-squares rows with scores of 0.00 kept are those of Online Resource 3, to four decimals.

The near-normal vision subgroup is that of Table 2 (at least 80 letters in both eyes and no reported cataract or other eye disease). The outside-subgroup rows are separate models, and the one-model rows add the three-way product of the descriptor, Birmingham, and the subgroup to the primary model. The leave-one-out range covers 2,030 refits, and removing any of 13 participants moved the product term by more than a tenth of its standard error.

Worse-eye and better-eye models have one row per participant and heteroskedasticity-robust errors. The worse eye is the eye with the lower photopic score, scores of 0.00 included, and the better eye the one with the higher score. Contrast sensitivity and acuity were standardized (SD 0.179 log units and 9.1 letters, in the 4,016 eyes of 2,019 participants with both scores) and compared through the slope of their difference, with errors clustered on participant. Release 3.0.0 autorefraction sphere values were nearly all positive (12 of 4,474 eyes negative), consistent with missing minus signs, so sphere and cylinder entered as absolute values. Years of age are the estimate divided by the age coefficient per year, with a delta-method interval. They describe a cross-sectional age difference, not change within a person.

The joint model enters the natural logs of each home’s daytime 910 nm and summed visible signals, each the median over days of the daily median, and the ratio model is the special case with equal and opposite coefficients. The difference of those two logs is a ratio of medians, while the descriptor is a median of reading-level ratios (Pearson correlation 0.97 between them), so the exact model adds ln(visible) to the descriptor itself: its ln(visible) coefficient is zero if the ratio carries all the information in the two signals. The exact-model and near-normal rows come from a later scripted run that first reproduced the same counts and estimates. The daily-sum descriptor is the median over days of the log of each day’s summed 910 nm signal over its summed visible signal (Spearman 0.95 with the primary descriptor). Splines are restricted cubic splines with knots at the 5th, 35th, 65th, and 95th percentiles, and the descriptor contrasts are adjusted differences in log units between percentiles of the ratio among analyzed homes.

Steps are median daily steps between 08:00 and 24:00 from the release’s wearable activity data. Homes with LED-like evenings have an evening ratio at or below the cohort median of the midday ratio (-0.93 natural-log units). Higher evening ratios mark thermal sources (incandescent or halogen lamps, or heaters), seen in 17% of Seattle, 10% of San Diego, and 17% of Birmingham homes with an evening descriptor. The temperature rise is the 95th percentile of the sensor’s internal temperature between 08:00 and 18:00 minus its median between 00:00 and 06:00 (median 2.0 to 2.2 degrees by site, Spearman 0.02 with the daytime ratio). Split-half reliability compares odd- and even-numbered evening days, with 3 or more in each half and a bootstrap interval over homes, so it covers more homes (1,703) than the evening descriptor, which needs 7 eligible days (1,603). By site it was 0.87 to 0.92, against 0.95 for the daytime descriptor.

The participants not analyzed are the 240 with a photopic score who lacked a daytime descriptor or a covariate. Counts marked Withheld would differ from a count printed in the manuscript or this table by fewer than 10. Saturation could not be counted, because channel values reach 44.7 and the channels’ full scale is undocumented. Readings within 3 increments of zero on the 910 nm channel made up 0.00% of daytime readings and a median of 6% to 8% of evening readings by site.

##### b. Median share of the summed visible signal in each band, by site

| Band | Seattle | San Diego | Birmingham |
| --- | --- | --- | --- |
| **Daytime, 08:00–18:00** | | | |
| 415 nm | 3.9% | 3.7% | 4.1% |
| 445 nm | 5.8% | 5.6% | 5.9% |
| 480 nm | 8.0% | 8.1% | 7.8% |
| 515 nm | 10.9% | 11.1% | 10.6% |
| 555 nm | 14.1% | 14.1% | 13.5% |
| 590 nm | 16.1% | 16.2% | 16.1% |
| 630 nm | 19.4% | 19.6% | 19.5% |
| 680 nm | 20.5% | 20.9% | 21.1% |
| Homes | 755 | 622 | 692 |
| **Evening, 20:00–24:00** | | | |
| 415 nm | 1.9% | 1.7% | 1.8% |
| 445 nm | 3.8% | 3.5% | 3.9% |
| 480 nm | 5.1% | 4.7% | 5.2% |
| 515 nm | 8.6% | 8.2% | 8.4% |
| 555 nm | 14.5% | 14.7% | 14.8% |
| 590 nm | 20.4% | 20.6% | 21.3% |
| 630 nm | 25.6% | 26.9% | 25.7% |
| 680 nm | 17.9% | 18.0% | 16.5% |
| Homes | 624 | 485 | 543 |

Each band’s share of the summed visible signal: each day’s sums, the median over days with 50 or more readings, then the median over homes with 7 or more such days. Shares are medians, so a column need not sum to 100%. The shares need no 910 nm reading, so more homes qualify in the evening (1,652) than for the evening descriptor (1,603), which drops readings whose 910 nm value is zero or less. The shares were nearly identical at the three sites, while Birmingham homes had higher ratios (Table 1), so the sites differed in the 910 nm channel rather than in the visible spectrum, for reasons this study cannot identify.

### Online Resource 9. Analyses by visual acuity and reported eye disease: the acuity of the analyzed eyes, near-normal vision, eye disease, each eye’s acuity, the two eyes of each participant, and retinal disease and glaucoma apart

Analyses by visual acuity and reported eye disease, chosen after the main results and scripted before they were run, in a separate run of the public release that first reproduced 16 counts and estimates reported in the manuscript. The split of reported eye disease into retinal disease and glaucoma (last block of b) was chosen after the eye-disease results above it. Estimates are differences in photopic contrast sensitivity, in log units, per IQR of the daytime descriptor (1.37 natural-log units), with 95% CIs, from the fully adjusted model, which each analysis extends. Each analysis was run three ways. A: the 4,040 analyzed eyes, with scores of 0.00 left out as in the primary analysis. B: the same 2,030 participants’ 4,047 eyes, with the seven scores of 0.00 kept as values. C: a Tobit model on the same 4,047 eyes, with those seven censored below 0.04, the chart’s lowest score. Numbers in parentheses after a group are its participants, or its eyes where stated.

#### a. Visual acuity of the analyzed eyes

| Letters (85 = 20/20) | Mean (SD) | Median (IQR) | 10th, 90th, 95th, and 99th percentiles |
| --- | --- | --- | --- |
| Each eye (4,016 eyes) | 82.9 (9.1) | 85 (79–89) | 73, 91, 93, 97 |
| Better-seeing eye of each participant | 85.7 (6.7) | 87 (82–90) | 77, 93, 95, 98 |
| Worse-seeing eye of each participant | 80.1 (10.2) | 82 (76–87) | 70, 90, 91, 95 |
| **Each eye, by site** | | | |
| Seattle | — | 85 (80–89) | — |
| San Diego | — | 82 (76–87) | — |
| Birmingham | — | 87 (81–90) | — |

Letter scores on the electronic chart (85 letters = 20/20, 70 = 20/40, 5 letters a line) in the 4,016 of the 4,040 analyzed eyes with a score, from 2,019 participants. The better- and worse-seeing eyes are each participant’s eyes with more and fewer letters, the same eye where only one was scored. In Snellen terms, the median eye saw about 20/20, the mean about 20/22, and the middle half about 20/17 to 20/26. By score, 2,047 eyes read 85 letters or more (51%), 922 read 80 to 84, 808 read 70 to 79 (20/32 to 20/40), and 239 fewer than 70 (6%, worse than 20/40). The most common score was 90 letters (7% of eyes). The 90th, 95th, and 99th percentiles differ, so the chart’s top line did not cap the scores. Each percentile shown is a score shared by at least 10 eyes. Photopic contrast sensitivity in the same eyes had a mean of 1.57 (SD 0.18) and a median of 1.60 log units. — means not computed. SD, standard deviation; IQR, interquartile range.

#### b. Estimates

| Analysis (participants) | A: scores of 0.00 left out | B: kept as 0.00 | C: Tobit at 0.04 |
| --- | --- | --- | --- |
| **Near-normal vision against everyone else** | | | |
| Near-normal, separate model (880) | 0.0134 (0.0041 to 0.0226), p=0.005 | 0.0134 (0.0041 to 0.0226), p=0.005 | 0.0134 (0.0041 to 0.0226), p=0.005 |
| Everyone else, separate model (1,150) | 0.0124 (-0.0021 to 0.0268), p=0.093 | 0.0190 (0.0025 to 0.0355), p=0.024 | 0.0189 (0.0025 to 0.0354), p=0.024 |
| Difference, everyone else minus near-normal (2,030) | -0.0029 (-0.0196 to 0.0137), p=0.732 | 0.0021 (-0.0158 to 0.0201), p=0.815 | 0.0021 (-0.0158 to 0.0200), p=0.820 |
| Difference, Seattle and San Diego | 0.0167 (-0.0029 to 0.0362), p=0.095 | 0.0146 (-0.0055 to 0.0346), p=0.154 | 0.0146 (-0.0054 to 0.0346), p=0.152 |
| Difference, Birmingham | -0.0310 (-0.0618 to -0.0001), p=0.049 | -0.0066 (-0.0453 to 0.0320), p=0.737 | -0.0069 (-0.0454 to 0.0315), p=0.724 |
| Difference, Birmingham minus Pacific | -0.0476 (-0.0842 to -0.0111), p=0.011 | -0.0212 (-0.0648 to 0.0224), p=0.341 | -0.0215 (-0.0649 to 0.0218), p=0.330 |
| Difference, slope also varying with age and region | -0.0034 (-0.0244 to 0.0175), p=0.747 | 0.0038 (-0.0189 to 0.0266), p=0.740 | 0.0037 (-0.0189 to 0.0264), p=0.746 |
| **Reported eye disease** | | | |
| No reported eye disease (1,275) | 0.0113 (0.0023 to 0.0204), p=0.014 | 0.0133 (0.0038 to 0.0227), p=0.006 | 0.0132 (0.0038 to 0.0227), p=0.006 |
| Any reported eye disease (755) | 0.0128 (-0.0057 to 0.0314), p=0.176 | 0.0191 (-0.0017 to 0.0399), p=0.072 | 0.0190 (-0.0017 to 0.0398), p=0.072 |
| Difference, any eye disease minus none | 0.0015 (-0.0189 to 0.0218), p=0.888 | 0.0058 (-0.0164 to 0.0281), p=0.607 | 0.0058 (-0.0164 to 0.0280), p=0.609 |
| Difference, Seattle and San Diego | 0.0182 (-0.0078 to 0.0442), p=0.170 | 0.0143 (-0.0126 to 0.0412), p=0.297 | 0.0144 (-0.0125 to 0.0412), p=0.294 |
| Difference, Birmingham | -0.0213 (-0.0549 to 0.0123), p=0.215 | -0.0017 (-0.0457 to 0.0424), p=0.941 | -0.0019 (-0.0457 to 0.0419), p=0.932 |
| Difference, Birmingham minus Pacific | -0.0394 (-0.0823 to 0.0034), p=0.071 | -0.0160 (-0.0685 to 0.0366), p=0.551 | -0.0163 (-0.0685 to 0.0360), p=0.542 |

| Analysis (participants) | A: scores of 0.00 left out | B: kept as 0.00 | C: Tobit at 0.04 |
| --- | --- | --- | --- |
| Cataract and no other eye disease, three groups (436) | -0.0045 (-0.0238 to 0.0149), p=0.652 | -0.0042 (-0.0253 to 0.0169), p=0.697 | -0.0042 (-0.0253 to 0.0169), p=0.696 |
| Other eye disease, three groups (319) | 0.0349 (0.0012 to 0.0686), p=0.043 | 0.0486 (0.0110 to 0.0863), p=0.011 | 0.0485 (0.0110 to 0.0860), p=0.011 |
| Three slopes equal, chi-square on 2 df | 4.29, p=0.117 | 5.99, p=0.050 | 6.00, p=0.050 |
| **Each eye’s own acuity, as a continuous modifier** | | | |
| Slope at 85 letters (20/20) | 0.0106 (0.0033 to 0.0179), p=0.005 | 0.0107 (0.0033 to 0.0180), p=0.004 | 0.0107 (0.0033 to 0.0180), p=0.004 |
| Slope at 75 letters (20/32) | 0.0153 (-0.0020 to 0.0326), p=0.084 | 0.0157 (-0.0021 to 0.0335), p=0.083 | 0.0157 (-0.0020 to 0.0335), p=0.082 |
| Slope at 65 letters (20/50) | 0.0200 (-0.0127 to 0.0528), p=0.230 | 0.0208 (-0.0129 to 0.0544), p=0.226 | 0.0208 (-0.0128 to 0.0543), p=0.225 |
| Change in slope per 10 letters worse | 0.0047 (-0.0115 to 0.0209), p=0.566 | 0.0051 (-0.0116 to 0.0217), p=0.551 | 0.0051 (-0.0115 to 0.0217), p=0.549 |
| Change, Seattle and San Diego | 0.0167 (-0.0025 to 0.0360), p=0.088 | 0.0082 (-0.0166 to 0.0331), p=0.516 | 0.0084 (-0.0163 to 0.0330), p=0.505 |
| Change, Birmingham | 0.0100 (-0.0148 to 0.0348), p=0.428 | 0.0206 (-0.0023 to 0.0434), p=0.077 | 0.0209 (-0.0025 to 0.0444), p=0.080 |
| Change, Birmingham minus Pacific | -0.0067 (-0.0381 to 0.0247), p=0.676 | 0.0123 (-0.0214 to 0.0461), p=0.474 | 0.0125 (-0.0215 to 0.0466), p=0.470 |
| Change, slope also varying with age and region | 0.0037 (-0.0137 to 0.0211), p=0.680 | 0.0042 (-0.0136 to 0.0219), p=0.643 | 0.0042 (-0.0135 to 0.0219), p=0.642 |
| **Each eye’s own acuity, in bands** | | | |
| 85 letters or more, 20/20 or better (2,047 eyes) | 0.0086 (0.0002 to 0.0170), p=0.044 | 0.0090 (0.0005 to 0.0174), p=0.038 | 0.0089 (0.0005 to 0.0174), p=0.037 |
| 80 to 84 letters, about 20/25 (922 eyes) | 0.0141 (0.0003 to 0.0280), p=0.046 | 0.0146 (0.0007 to 0.0285), p=0.039 | 0.0146 (0.0007 to 0.0285), p=0.039 |

| Analysis (participants) | A: scores of 0.00 left out | B: kept as 0.00 | C: Tobit at 0.04 |
| --- | --- | --- | --- |
| 70 to 79 letters, 20/32 to 20/40 (808 eyes) | 0.0187 (0.0019 to 0.0355), p=0.029 | 0.0191 (0.0022 to 0.0359), p=0.026 | 0.0190 (0.0023 to 0.0358), p=0.026 |
| Under 70 letters, worse than 20/40 (239 eyes) | 0.0007 (-0.0644 to 0.0658), p=0.983 | 0.0023 (-0.0670 to 0.0716), p=0.947 | 0.0023 (-0.0667 to 0.0713), p=0.948 |
| Four slopes equal, chi-square on 3 df | 1.50, p=0.683 | 1.46, p=0.692 | 1.47, p=0.690 |
| **The same participant’s two eyes, 5 letters or more apart (876)** | | | |
| Worse-seeing eye | 0.0200 (-0.0036 to 0.0436), p=0.096 | 0.0216 (-0.0044 to 0.0476), p=0.104 | — |
| Better-seeing eye | 0.0093 (-0.0064 to 0.0249), p=0.245 | 0.0104 (-0.0054 to 0.0261), p=0.197 | — |
| Difference, worse minus better | 0.0140 (-0.0026 to 0.0305), p=0.099 | 0.0128 (-0.0041 to 0.0296), p=0.137 | — |
| Difference, Seattle and San Diego | 0.0177 (-0.0017 to 0.0371), p=0.074 | 0.0156 (-0.0043 to 0.0355), p=0.124 | — |
| Difference, Birmingham | 0.0069 (-0.0234 to 0.0372), p=0.655 | 0.0075 (-0.0229 to 0.0379), p=0.630 | — |
| **The same participant’s two eyes, 10 letters or more apart (313)** | | | |
| Worse-seeing eye | 0.0331 (-0.0213 to 0.0875), p=0.233 | 0.0352 (-0.0274 to 0.0978), p=0.271 | — |
| Better-seeing eye | 0.0036 (-0.0251 to 0.0324), p=0.804 | 0.0067 (-0.0224 to 0.0358), p=0.652 | — |
| Difference, worse minus better | 0.0230 (-0.0140 to 0.0600), p=0.222 | 0.0172 (-0.0208 to 0.0552), p=0.376 | — |
| Difference, Seattle and San Diego | 0.0225 (-0.0177 to 0.0627), p=0.273 | 0.0167 (-0.0249 to 0.0583), p=0.431 | — |
| Difference, Birmingham | 0.0242 (-0.0521 to 0.1005), p=0.534 | 0.0181 (-0.0585 to 0.0948), p=0.643 | — |
| **Better-seeing eye worse than 20/40** | | | |

| Analysis (participants) | A: scores of 0.00 left out | B: kept as 0.00 | C: Tobit at 0.04 |
| --- | --- | --- | --- |
| Better-seeing eye 70 letters or more (1,973) | 0.0122 (0.0036 to 0.0208), p=0.006 | 0.0154 (0.0062 to 0.0246), p=0.001 | 0.0153 (0.0061 to 0.0245), p=0.001 |
| Better-seeing eye under 70 letters (46) | -0.0013 (-0.1132 to 0.1107), p=0.982 | 0.0216 (-0.1175 to 0.1606), p=0.761 | 0.0213 (-0.1170 to 0.1596), p=0.763 |
| Difference, under 70 minus 70 or more | -0.0135 (-0.1259 to 0.0990), p=0.814 | 0.0062 (-0.1331 to 0.1455), p=0.931 | 0.0060 (-0.1326 to 0.1445), p=0.933 |
| **Retinal disease and glaucoma apart, chosen after the eye-disease results above** | | | |
| No reported eye disease (1,275) | 0.0113 (0.0023 to 0.0203), p=0.014 | 0.0131 (0.0037 to 0.0226), p=0.006 | 0.0131 (0.0037 to 0.0225), p=0.006 |
| Cataract only (436) | -0.0045 (-0.0238 to 0.0149), p=0.649 | -0.0042 (-0.0254 to 0.0169), p=0.694 | -0.0042 (-0.0253 to 0.0168), p=0.692 |
| Retinal disease (195) | 0.0575 (0.0098 to 0.1052), p=0.018 | 0.0750 (0.0229 to 0.1272), p=0.005 | 0.0748 (0.0229 to 0.1268), p=0.005 |
| Glaucoma without retinal disease (124) | -0.0025 (-0.0377 to 0.0327), p=0.888 | 0.0034 (-0.0394 to 0.0462), p=0.876 | 0.0033 (-0.0393 to 0.0459), p=0.878 |
| Difference, retinal disease minus none | 0.0462 (-0.0023 to 0.0947), p=0.062 | 0.0619 (0.0091 to 0.1147), p=0.022 | 0.0617 (0.0091 to 0.1143), p=0.022 |
| Difference, glaucoma without retinal disease minus none | -0.0138 (-0.0501 to 0.0225), p=0.456 | -0.0097 (-0.0534 to 0.0340), p=0.662 | -0.0098 (-0.0533 to 0.0337), p=0.659 |
| Four slopes equal, chi-square on 3 df | 6.43, p=0.093 | 8.08, p=0.044 | 8.10, p=0.044 |
| Retinal disease, Seattle and San Diego | 0.0984 (0.0303 to 0.1664), p=0.005 | 0.0986 (0.0309 to 0.1663), p=0.004 | 0.0986 (0.0310 to 0.1662), p=0.004 |
| Retinal disease, Birmingham | 0.0037 (-0.0553 to 0.0626), p=0.903 | 0.0510 (-0.0334 to 0.1354), p=0.236 | 0.0504 (-0.0333 to 0.1342), p=0.238 |
| Retinal minus none, Seattle and San Diego | 0.0830 (0.0144 to 0.1517), p=0.018 | 0.0832 (0.0149 to 0.1516), p=0.017 | 0.0832 (0.0150 to 0.1514), p=0.017 |
| Retinal minus none, Birmingham | 0.0014 (-0.0608 to 0.0636), p=0.965 | 0.0436 (-0.0437 to 0.1309), p=0.328 | 0.0431 (-0.0435 to 0.1297), p=0.330 |

| Analysis (participants) | A: scores of 0.00 left out | B: kept as 0.00 | C: Tobit at 0.04 |
| --- | --- | --- | --- |
| Retinal minus none, Birmingham minus Pacific | -0.0817 (-0.1746 to 0.0112), p=0.085 | -0.0396 (-0.1508 to 0.0715), p=0.484 | -0.0401 (-0.1506 to 0.0703), p=0.476 |
| Retinal disease without glaucoma (152) | 0.0484 (0.0005 to 0.0963), p=0.048 | 0.0624 (0.0070 to 0.1178), p=0.027 | 0.0622 (0.0071 to 0.1173), p=0.027 |
| Difference from none | 0.0372 (-0.0117 to 0.0860), p=0.136 | 0.0493 (-0.0067 to 0.1054), p=0.085 | 0.0492 (-0.0066 to 0.1050), p=0.084 |
| Glaucoma with or without retinal disease (167) | 0.0213 (-0.0269 to 0.0695), p=0.387 | 0.0341 (-0.0175 to 0.0858), p=0.195 | 0.0340 (-0.0175 to 0.0854), p=0.196 |
| Difference from none | 0.0100 (-0.0389 to 0.0590), p=0.687 | 0.0210 (-0.0312 to 0.0733), p=0.430 | 0.0209 (-0.0311 to 0.0729), p=0.431 |
| Diabetic retinopathy only (64) | 0.0467 (-0.0058 to 0.0992), p=0.081 | 0.0768 (-0.0024 to 0.1560), p=0.057 | 0.0764 (-0.0022 to 0.1550), p=0.057 |
| Difference from none | 0.0358 (-0.0173 to 0.0890), p=0.186 | 0.0640 (-0.0155 to 0.1435), p=0.115 | 0.0637 (-0.0152 to 0.1425), p=0.114 |
| Macular degeneration only (91) | 0.0149 (-0.0577 to 0.0876), p=0.687 | 0.0332 (-0.0439 to 0.1102), p=0.399 | 0.0329 (-0.0438 to 0.1097), p=0.400 |
| Difference from none | 0.0040 (-0.0694 to 0.0775), p=0.914 | 0.0204 (-0.0573 to 0.0981), p=0.607 | 0.0202 (-0.0571 to 0.0975), p=0.609 |
| Retinal vein occlusion only (16) | 0.0660 (-0.0190 to 0.1510), p=0.128 | 0.0683 (-0.0154 to 0.1519), p=0.110 | 0.0682 (-0.0152 to 0.1517), p=0.109 |
| Difference from none | 0.0551 (-0.0303 to 0.1405), p=0.206 | 0.0555 (-0.0285 to 0.1395), p=0.195 | 0.0555 (-0.0283 to 0.1393), p=0.194 |
| More than one retinal disease (24) | 0.1682 (0.0308 to 0.3056), p=0.016 | 0.1690 (0.0311 to 0.3068), p=0.016 | 0.1690 (0.0315 to 0.3064), p=0.016 |
| Difference from none | 0.1573 (0.0196 to 0.2951), p=0.025 | 0.1562 (0.0180 to 0.2944), p=0.027 | 0.1562 (0.0183 to 0.2941), p=0.026 |

Rows marked separate model are fitted within that group alone. In the other rows, each group has its own slope and level in one model, with the covariates of the fully adjusted model, and a difference is a group minus its reference (near-normal vision, no reported eye disease, or the better-seeing eye), so a positive difference is a stronger association with worse vision or with the disease. Near-normal vision is that of Table 2: at least 80 letters in both eyes and no reported cataract or other eye disease. No eye scored 0.00 is in the near-normal group, so its separate model is the same in A, B, and C. The near-normal rows come from a later scripted run that first reproduced the same 16 counts and estimates. Other eye disease is diabetic retinopathy, glaucoma, macular degeneration, or retinal vein occlusion, with or without cataract. Retinal disease is diabetic retinopathy, macular degeneration, or retinal vein occlusion, with or without cataract or glaucoma, and 43 of the 195 also reported glaucoma. A disease “only” has none of the other two retinal diseases. In the acuity rows, each eye’s own letter score enters the model with its product with the descriptor, and the four bands share one model. The two-eye rows have one row per participant with both eyes scored and the eyes at least 5 or 10 letters apart. Each eye’s score, and the worse-seeing eye’s score minus the better-seeing eye’s, were regressed on the descriptor and the model’s covariates (with the letter gap for the difference, so the difference is not the worse-eye estimate minus the better-eye estimate), with heteroskedasticity-robust errors. Both eyes share the home, the person, and the day of testing. A difference between two eyes has no single floor, so it was not fitted by Tobit (—). Regional rows let each group’s slope differ between Birmingham and the Pacific sites, and the age-and-region rows add products of the descriptor with age and with Birmingham. Differences detectable with 80% power, version A: near-normal against everyone else 0.024, any eye disease against none 0.029, per 10 letters 0.023, two eyes 5 or more letters apart 0.024 and 10 or more 0.053, better-seeing eye under 70 letters 0.161, retinal disease against none 0.069, glaucoma without retinal disease 0.052, diabetic retinopathy only 0.076, macular degeneration only 0.105, vein occlusion only 0.122, and more than one retinal disease 0.197. Groups of fewer than 10 participants get no row. Version B adds the seven eyes scored 0.00, so its counts of participants in the two-eye rows are withheld, because they differ from version A’s by fewer than 10. Eye disease is self-reported.

#### Online Resource References


1. AI-READI Consortium (2026) Data processing. AI-READI Dataset Docs (version 3.0.0), last updated 4 December 2026. https://docs.aireadi.org/docs/3/dataset/environment/. Accessed 7 December 2026
